# Development of the Cambridge Mitochondrial Visual Impairment - Inherited Optic Neuropathy Impact Questionnaire (mitoVISION-IQ)

**DOI:** 10.64898/2026.11.28.26369171

**Authors:** Benson S. Chen, Chloe Seikus, James Ferguson, Riddhima Gautam, Emma Harrison, Elizabeth Ashby, Charlotte Addy, Heather Biggs, Rahul Makam, Valerija Tadić, Mike Horton, Stephanie Archer, Patrick Yu-Wai-Man

## Abstract

**Purpose:** To develop the mitoVISION-IQ, a disease-specific patient-reported outcome measure for inherited optic neuropathies (IONs), including Leber hereditary optic neuropathy (LHON) and dominant optic atrophy (DOA).

**Methods:** A multi-phase mixed-methods study was conducted. Concept elicitation interviews informed development of a conceptual framework and generation of 63 draft items. Items were refined through three rounds of cognitive debriefing interviews. A 29-item instrument was subsequently piloted in an international cohort of people affected by LHON or DOA. Acceptability and perceived content coverage were assessed using the QQ-10. Rasch analysis was undertaken to examine the dimensional structure of the draft instrument and inform its underlying measurement model.

**Results:** Concept elicitation identified three overarching domains of vision-related quality of life: physical, social, and mental health. Cognitive debriefing refined 63 draft items to a 29-item questionnaire. In the international pilot cohort (n=167), QQ-10 responses indicated high perceived value and low respondent burden. The 29 items did not function as a single unidimensional scale. Rasch analysis supported three separate scales comprising 23 items: Visual Functioning (10 items), Social Functioning (7 items), and Mental Wellbeing (6 items). The final scales demonstrated acceptable model fit, unidimensionality, and reliability. No individual items required recoding or rescoring; local dependencies were addressed by combining items into super-items or removing individual items.

**Conclusions:** The mitoVISION-IQ is a patient-derived PROM developed for people with LHON or DOA. Preliminary psychometric evaluation supports three distinct domain scales rather than a single total score. Further evaluation of reliability, validity, responsiveness, and cross-cultural performance is required.

## INTRODUCTION

Inherited optic neuropathies (IONs), most commonly Leber hereditary optic neuropathy (LHON) and dominant optic atrophy (DOA), are characterised by progressive optic nerve dysfunction and irreversible visual impairment [1]. Although the clinical course varies, affected individuals typically experience substantial central vision loss, often during adolescence or early adulthood, with long-term consequences for education, employment, independence, and social participation. The impact of IONs extends beyond visual acuity. Individuals consistently describe difficulties relating to mobility, communication, emotional wellbeing, identity, and social role participation [2–4]. These experiences reflect a broader construct of vision-related quality of life (VRQoL), which cannot be fully captured by visual function measures alone.

Patient-reported outcome measures (PROMs) are increasingly used in ophthalmic research and clinical trials to quantify the lived impact of disease. However, commonly used instruments such as the 25-item National Eye Institute Visual Function Questionnaire (NEI-VFQ-25) and 14-item Visual Function Index (VF-14) were not designed specifically for IONs [5]. Prior work has demonstrated limitations in their content validity within this population, including incomplete coverage of psychosocial domains and poor relevance of several activity-based items in individuals with severe or long-standing vision loss [6, 7].

Qualitative evidence in IONs suggests that vision-related quality of life encompasses visual functioning, social functioning, and mental wellbeing [4]. Existing PROMs do not systematically capture these domains in a condition-specific manner. We therefore aimed to develop and undertake preliminary psychometric evaluation of a disease-specific PROM for IONs using a structured, patient-centred mixed-methods approach: the Cambridge Mitochondrial Visual Impairment - Inherited Optic Neuropathy Impact Questionnaire (mitoVISION-IQ).

## METHODS

### Study Design

This multi-phase mixed-methods study incorporated qualitative instrument development and quantitative psychometric evaluation, informed by patient-focused outcome measure guidance and COSMIN recommendations for content validity [8–12]. Ethical approval was obtained from the Yorkshire and the Humber-Sheffield Research Ethics Committee (21/YH/0098), and all participants provided informed consent. Development comprised concept elicitation interviews, three iterative rounds of cognitive debriefing, and international pilot testing with psychometric evaluation.

### Phase 1: Concept Elicitation Interviews

Adults (≥16 years) with genetically confirmed LHON or DOA were recruited from specialist neuro-ophthalmology and mitochondrial disease clinics and patient organisations. Purposive sampling ensured variation in age, sex, and disease duration.

Semi-structured interviews, developed with a patient advisory group, explored the lived experience of vision loss, including functional limitations, emotional responses, and social participation. Interviews were led by a medically qualified researcher with subject knowledge (B.S.C.), supported by a psychology-trained research assistant with qualitative research experience (C.S.) and a psychology-trained researcher with lived experience of LHON (J.F.). Interviews were audio-recorded, transcribed verbatim, and analysed using inductive coding.

B.S.C. and C.S. independently coded three transcripts to generate and cross-check initial codes. B.S.C. coded the remaining transcripts, and C.S. reviewed the final two transcripts for consistency and data saturation. Candidate themes and concepts were discussed and refined by the researchers, with input from the patient advisory group. Further methodological details, including the interview guide and analytic approach, have been reported previously [4].

Codes were grouped into higher-order concepts and organised into a conceptual framework comprising three core domains (physical health, mental health, and social health). An initial item pool was generated directly from participant language and written in a consistent format, resulting in 63 draft items. The process was assisted by reviewing the wording of items from pre-existing PROMs, including the NEI-VFQ-25 [13], the VF-14 [14], and the 28-item version of the Impact of Vision Impairment (IVI) questionnaire [15]. In parallel, interview data were also analysed thematically to explore broader themes related to the vision-related quality of life of affected individuals. These findings are reported separately [4].

### Phase 2: Cognitive Debriefing Interviews

Cognitive debriefing was conducted in three iterative rounds (five participants per round) to assess item comprehensibility and relevance, response options, and recall period. Participants were trained in the think-aloud procedure using a practice exercise, then verbalised their thoughts as each item was read aloud. Spontaneous probes explored ease of understanding, clarity of meaning, and perceived relevance to quality of life [16]. The rounds provided iterative evidence about comprehensibility and relevance; potential gaps in comprehensiveness were also explored through the patient advisory group.

After each round, two investigators independently reviewed the items and classified them as retained, revised to improve clarity or alignment with the underlying concept, or removed. Decisions considered cognitive interview feedback (including persistent ambiguity or lack of relevance), ceiling or floor effects (>85% of responses at the minimum or maximum response option), and inter-item correlations to identify redundancy. Changes were agreed by consensus, with oversight from the patient advisory group.

Reporting periods of 7-days, 1-month, and 3-months were also assessed at this stage, as well as a Likert scale consisting of 4- or 5-levels. Each respondent in the cognitive interviews was invited to answer 5 items using a 4- or 5-level Likert scale and asked which format they preferred. After completion of the 5 items, respondents were asked whether a recall period of 7-days, 1-month, or 3-months would be preferred.

### Phase 3: Pilot Testing and Psychometric Evaluation

#### Pilot Testing

The draft mitoVISION-IQ was administered to an international cohort using an online questionnaire built with REDCap. The online layout of the self-administered questionnaire, including display and use of voice-to-text accessibility functions, was developed with the patient advisory group and tested by five affected individuals and their families prior to the pilot. A paper version of the draft instrument was also developed, to be self-administered during clinical encounters or for those unable to complete the online version.

The questionnaire invitation, accompanying explanatory document, and link to the draft mitoVISION-IQ were distributed to the three specialist clinics for people with mitochondrial diseases or IONs and five patient organisations (Cure ADOA Foundation, UK LHON Society, Lily Foundation, LHON Collective, and Autosomal Dominant Optic Atrophy Association). Potential participants were invited to pilot the draft instrument if they were aged ≥16 years, carried a genetic diagnosis of DOA or LHON, and self-identified as being affected by vision loss due to their ION.

Participants self-reported demographic and clinical characteristics, including sex, age, location, diagnosis, genetic variant, duration of vision loss, and visual acuity in each eye (if known). Snellen and decimal acuity values were converted to LogMAR. For off-chart acuity (>1.6 LogMAR), count-fingers and hand-movements acuity were assigned values of 2.0 and 3.0 LogMAR, respectively, based on previously described conventions [17]. Light-perception acuity was excluded from analysis.

Descriptive statistics were used to summarise participant characteristics, questionnaire responses, and incomplete responses. The QQ-10, a 10-item measure of the face validity, feasibility, and utility of patient questionnaires used in healthcare, was used to assess perceived relevance, comprehensiveness, value, and burden [18]. QQ-10 results were considered supplementary evidence of acceptability and perceived content coverage, rather than a formal assessment of content validity. Free-text responses were reviewed to identify concepts or concerns that participants considered missing from the questionnaire. Analyses were performed using SPSS Statistics (version 28.0.1.1, IBM Corp., Armonk, NY, USA).

#### Sample Size

We aimed to achieve a minimum sample size of 150. For Rasch analysis, an adequate sample size is primarily concerned with the degree of precision of the item calibration estimates for any given scale. A sample size of 150 respondents for any given item set would provide at least 95% confidence that item estimates were stable to within ± 0.5 logits [19].

#### Psychometric Evaluation

Rasch analysis evaluates whether observed responses conform to the expectations of a unidimensional measurement model and identifies item-level or scale-level departures from those expectations. When model assumptions are met, ordinal response data can be transformed into interval-level estimates expressed in logits.

Rasch analysis used the partial credit model in RUMM2030 (RUMM Laboratory, Perth, Australia). Missing and “not applicable” responses were treated as missing data. The draft questionnaire was initially assessed as a single scale to examine whether an overall score was supported. Subsequent analyses were conducted separately for the hypothesised domains/subscales. Model fit, response threshold ordering, unidimensionality, local item dependency, differential item functioning (DIF), targeting, floor and ceiling effects, and person separation index (PSI) were examined using established criteria [7].

Item-level χ² probabilities for model fit and differential item functioning (DIF) were evaluated using a Bonferroni-adjusted significance threshold. Local dependency between items was assessed using Yen’s Q3 residual correlation statistic. Residual correlations exceeding the mean residual correlation by more than 0.20 were considered indicative of potential local dependency. Where local dependency was identified, conceptually related items were combined into super-items or one item was removed, where appropriate. Other dependencies were retained when the items were considered to represent distinct constructs. No individual item responses were recoded or rescored.

Pearson’s correlations were used to examine associations between domain scales and between each scale and self-reported better-eye visual acuity.

## RESULTS

A total of 195 individuals participated across the three development phases (Figure 1). Phase 1 included 20 participants and Phase 2 included 15 participants, with 11 individuals participating in both phases (Table 1). A total of 171 participants were recruited for Phase 3, of whom four were excluded due to duplicate responses or incomplete questionnaires, leaving 167 participants in the pilot analysis.

**Figure 1.**
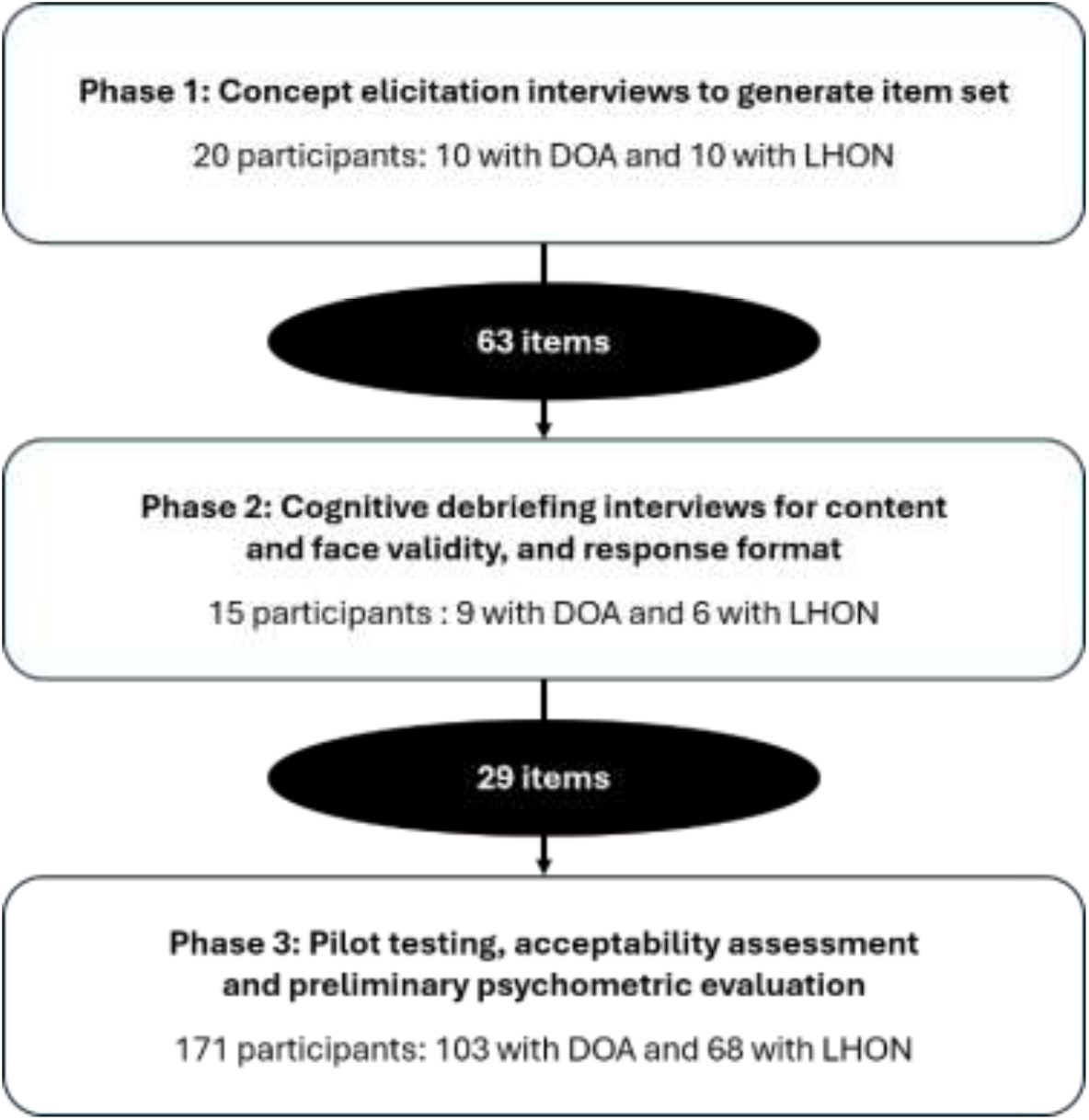
Flow diagram showing participants and items in each study phase. DOA: dominant optic atrophy; LHON: Leber hereditary optic neuropathy

**Table 1.** Characteristics of study participants in Phase 1 and Phase 2.

|  | Phase 1<br>n=20 | Phase 2<br>n=15 |
|---|---|---|
| Genetic diagnosis: |  |  |
| DOA: |  |  |
| *OPA1* variant | 10 (50%) | 9 (60%) |
| LHON: |  |  |
| m.11778G>A | 6 (30%) | 3 (20%) |
| m.3460G>A | 3 (15%) | 3 (20%) |
| m.14484T>C | 1 (5%) | - |
| Sex, female | 8 (40%) | 7 (46.7%) |
| Age: |  |  |
| <25 years | 8 (40%) | 3 (20%) |
| 25-50 years | 4 (20%) | 7 (46.7%) |
| >50 years | 8 (40%) | 5 (33.3%) |
| Duration of vision loss: |  |  |
| <2 years | 2 (10%) | 2 (13.3%) |
| 2 – 5 years | 4 (20%) | 2 (13.3%) |
| >5 years | 14 (70%) | 11 (73.3%) |
| Geographical location: |  |  |
| Rural | 5 (25%) | 3 (20%) |
| Urban | 15 (75%) | 12 (80%) |

DOA: dominant optic atrophy; LHON: Leber hereditary optic neuropathy

### Phase 1: Concept Elicitation Interviews

Concept elicitation interviews resulted in the generation of 63 items representing physical health (34 items), mental health (17 items), and social health (12 items) (Supplementary File 1). Within the physical health domain, 2 items were related to symptoms and 32 items were linked to vision-related function including activity limitation, mobility, and safety.

The response options for draft items fell into two categories: a ‘frequency’ response set that could be used to assess thoughts, behaviours and feelings, and an ‘intensity/severity’ response set, that could be used to assess the level of difficulty performing a vision-related activity. Vision-related activity limitation could also be assessed using a ‘frequency’ response set. To avoid the use of multiple response sets within the instrument, draft items were written so that a uniform response set assessing ‘frequency’ could be applied to all items.

### Phase 2: Cognitive Debriefing Interviews

Three iterative rounds of cognitive debriefing interviews were conducted. The item tracking matrix (Supplementary File 1) summarises the changes to the 63 items after each round of interviews.

After the first round of five interviews, 23 items were removed (20 because they were ambiguous or irrelevant and three because they were redundant), 14 were revised, and 26 were unchanged. After the second round, four further items were removed (one ambiguous, two with ceiling effects, and one with a floor effect), four were revised, and 32 were unchanged. After the third round, seven items were removed (two ambiguous, four with ceiling effects, and one redundant); 27 items were retained unchanged and two underwent minor wording changes. The two modified items were not re-tested in a subsequent cognitive-debriefing round.

Participants preferred the 1-month reporting period, as the 7-day period was too short for recounting events that occurred infrequently, such as “getting about in unfamiliar environments” and “interacting with strangers”. The 3-month period challenged the cognitive processes of respondents, as they had to recall the frequency at which some of the items occurred and then recount the number of times it was difficult to determine an average score in the last 3 months. Regarding the number of response levels, respondents preferred the 4-level response format as it was less cognitively demanding. The middle response categories (‘sometimes’ and ‘often’) in the 5-level response format were similar according to respondents.

The questionnaire taken forward to pilot testing comprised 29 items: 14 initially assigned to physical health, eight to mental health, and seven to social health (Table 2). The one-month recall period and four-level response format were selected: 0 (“a lot”), 1 (“sometimes”), 2 (“a little”), and 3 (“not at all”), with higher values indicating less frequent impact.

**Table 2.** The 29-item questionnaire following cognitive debriefing, with items mapped to the original conceptual framework.

| Item | Domain | Sub-Domain |
|---|---|---|
| 1. Looking after your appearance, e.g. grooming, shaving, or makeup | Physical Health | Function |
| 2. Picking and matching clothes of different colours | Physical Health | Function |
| 3. Opening packaging, e.g. food | Physical Health | Function |
| 4. Preparing yourself a meal from scratch | Physical Health | Function |
| 5. Watching and enjoying programmes on TV | Physical Health | Function |
| 6. Getting about outdoors in familiar environments | Physical Health | Function |
| 7. Getting about in unfamiliar environments | Physical Health | Function |
| 8. Travelling or using public transport | Physical Health | Function |
| 9. Taking extra care when crossing the street | Physical Health | Function |
| 10. Taking extra care when going down steps or stairs | Physical Health | Function |
| 11. Reading a menu | Physical Health | Function |
| 12. Using a computer | Physical Health | Function |
| 13. Shopping in a store | Physical Health | Function |
| 14. Bothered by glare or light sensitivity | Physical Health | Symptoms |
| 15. Felt like you were missing out | Mental Health | Cognition |
| 16. Felt worried about coping with everyday life | Mental Health | Cognition |
| 17. Felt like you were a burden | Mental Health | Cognition |
| 18. Felt guilty | Mental Health | Cognition |
| 19. Felt embarrassed | Mental Health | Affect |
| 20. Felt lonely or isolated | Mental Health | Affect |
| 21. Felt sad or low | Mental Health | Affect |
| 22. Felt embarrassed asking for help | Mental Health | Behaviour |
| 23. Taking part in social activities | Social Health | Function |
| 24. Fulfilling your roles and duties at work or at home | Social Health | Function |
| 25. Felt worried about your financial situation | Social Health | Function |
| 26. Your ability to educate yourself, study, or take part in training | Social Health | Function |
| 27. Needed help from others | Social Health | Function |
| 28. Recognising faces or facial expressions | Social Health | Relationships |
| 29. Interacting with strangers | Social Health | Relationships |

DOA: dominant optic atrophy; LHON: Leber hereditary optic neuropathy

### Phase 3: Pilot Testing and Psychometric Evaluation

A total of 167 participants completed the draft mitoVISION-IQ (Table 3); 138 (83%) completed the online version. Most participants were female (52%) and resided outside the UK (58%). The cohort predominantly comprised adults aged 25 years or older (78%), including 40% older than 50 years. Approximately 60% had DOA and 40% had LHON. The three primary LHON mutations accounted for 37% of the total cohort and 91% of participants with LHON. Most participants (72%) had experienced vision loss for more than five years. Usable self-reported better-eye visual acuity data were available for 93 participants.

**Table 3.** Participant demographic and clinical characteristics.

| Characteristic | n=167 |
|---|---|
| Sex:<br>Female<br>Male | 87 (52.1%)<br>80 (47.9%) |
| Current age:<br><25 years<br>25 – 50 years<br>>50 years | 37 (22.2%)<br>64 (38.3%)<br>66 (39.5%) |
| Residence:<br>United Kingdom<br>Outside United Kingdom | 70 (41.9%)<br>97 (58.1%) |
| Diagnosis:<br>Dominant Optic Atrophy<br>Leber Hereditary Optic Neuropathy | 100 (59.9%)<br>67 (40.1%) |
| Genotype:<br>*OPA1* variant<br>m.11778G>A in *MT-ND4*<br>m.3460G>A in *MT-ND1*<br>m.14484T>C in *MT-ND6*<br>m.14475A>G in *MT-ND6*<br>m.4171C>A in *MT-ND1*<br>c.152A>G in *DNAJC30*<br>Unknown/Unsure | 100 (59.9%)<br>40 (24.0%)<br>14 (8.4%)<br>7 (4.2%)<br>1 (0.6%)<br>1 (0.6%)<br>1 (0.6%)<br>3 (1.8%) |
| Duration of vision loss:<br><1 year<br>1 – 5 years<br>>5 years | 4 (2.4%)<br>43 (25.7%)<br>120 (71.9%) |
| LogMAR acuity in better eye:<br>≤1.0<br>>1.0 to ≤1.6<br>>1.6 | n=93<br>59 (63.4%)<br>19 (20.4%)<br>15 (16.1%) |

LogMAR: logarithm of the minimum angle of resolution

#### Incomplete Responses

We considered missing responses and “not applicable” responses as both being incomplete. The rate of incomplete responses is summarised in Supplementary Table S1. Overall, the rate was low, with 25 items having a completion rate better than 96%.

Twelve items had no missing responses. The remaining items had three or fewer missing responses per item. There was no systematic pattern of missing responses evident. The items with the highest rate of “not applicable” responses were “travelling or using public transport” (10.7%), “your ability to educate yourself, study, or take part in training” (9.5%), “fulfilling your roles and duties at work or at home” (7.7%), and “preparing yourself a meal from scratch” (5.3%). The remaining items had a “not applicable” response rate of less than 4%, including three items that received no “not applicable” responses (“opening packaging, e.g. food”, “getting about outdoors in familiar environments”, and “feel like you were missing out”). Supplementary Table S2 provides further exploratory analysis of factors associated with a “not applicable” response.

#### Acceptability and Perceived Content Coverage

A total of 156 participants completed the QQ-10 questionnaire. Responses to each item of the QQ-10 are shown in Figure 2. Regarding the relevance of the draft mitoVISION-IQ, the mean (±SD) relevance score (“relevant to my condition”) was 81.7% (±22.1). The mean comprehensiveness score (“included all aspects of my condition”) was 70.6% (±24.2). From a practical standpoint, participants did not find the draft mitoVISION-IQ to be “too complicated” [mean score (±SD), 9.5% (±16.4)]. However, the length of the instrument may have been perceived as “too long” by some participants [22.1% (±24.3)]. Although some participants found the mitoVISION-IQ “too embarrassing” [16.3% (±22.4)] or upsetting [17.0% (±23.9)], most participants reported that they were “happy to complete it again” [86.5% (±20.4)]. Overall, the mean ‘Value’ score was 77.7% (±14.4), and the mean ‘Burden’ score was 16.1% (±16.4). Free-form responses from the QQ-10 are summarised in Supplementary File 2.

**Figure 2.**
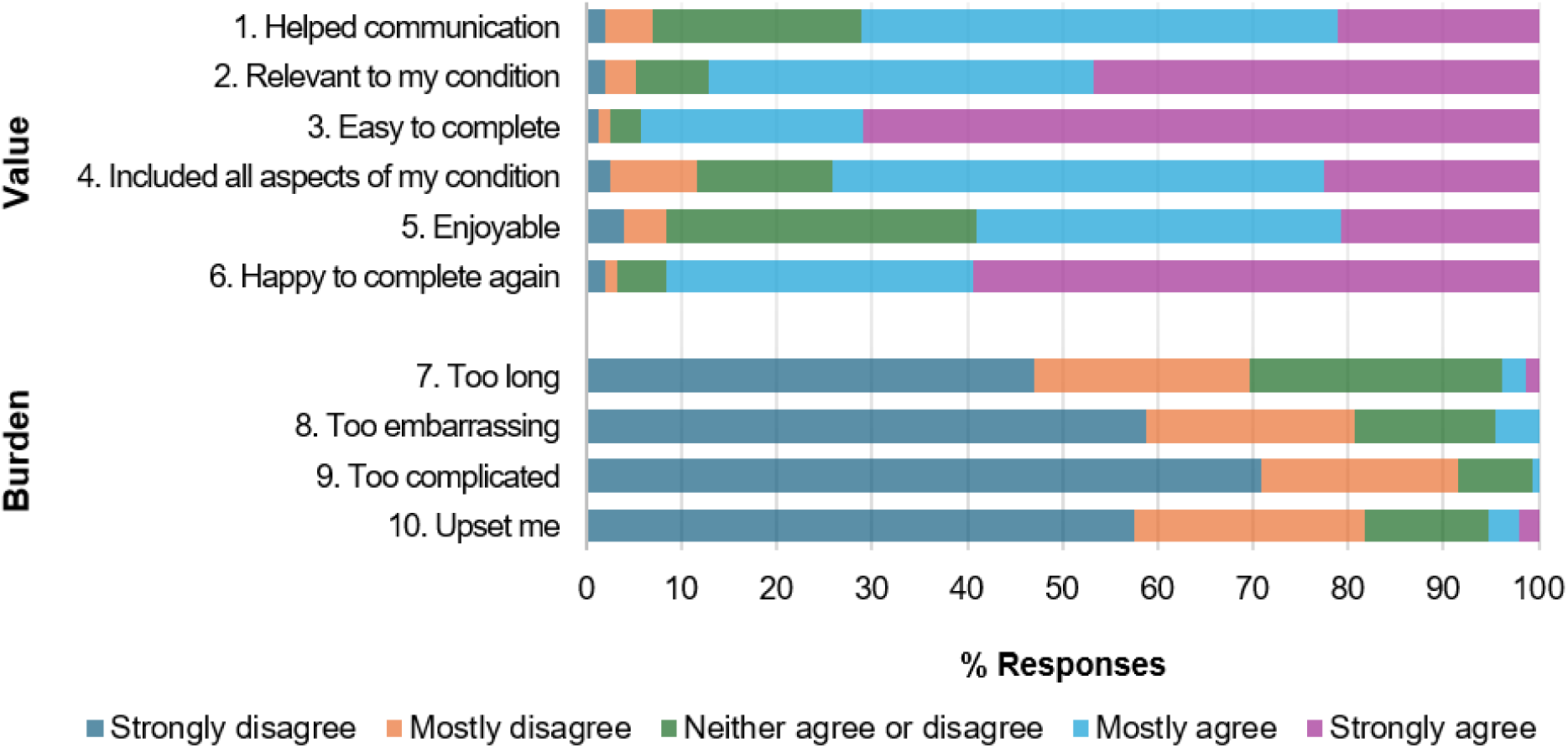
Responses to items of the QQ-10 in relation to the draft mitoVISION-IQ.

#### Rasch Analysis

Initial fit of the complete 29-item draft mitoVISION-IQ to the Rasch model was poor (χ²(58)=118.3, P<.001). Two items (“bothered by glare and light sensitivity” and “felt worried about your financial situation”) showed misfit, with standardised residuals exceeding ±2.5 and significant item χ² tests. Six items showed disordered response thresholds, reflecting underuse of the “sometimes” category for two items and the “a little” category for four items. Testing for local dependency identified 49 of 406 item pairs. The “shopping” item showed uniform DIF by participant location and age; no DIF was identified by diagnosis, sex, or duration of vision loss for the other items. The initial 29-item set was not unidimensional. The proportion of significant paired t-tests was 27.1% (95% CI, 23.8 to 30.4%), above the prespecified 5% threshold. The overall PSI was 0.94, with no meaningful floor or ceiling effects. Person and item locations indicated broadly appropriate targeting.

##### Visual Functioning Scale

The Visual Functioning scale was constructed from the 13 items hypothesised to represent visual functioning within the original physical health domain (Table 4). Initial fit was poor (χ²(26)=41.0, P=.031). “Taking extra care when going down steps or stairs” showed misfit, and “preparing yourself a meal from scratch” showed DIF by diagnosis and duration of vision loss; both were removed. “Travelling or using public transport” was also removed because of its high incomplete-response rate and local dependency with “shopping in a store” and “getting about in unfamiliar environments”. “Using a computer” and “watching and enjoying programmes on TV” were locally dependent (Q3 = 0.208, exceeding the criterion of 0.123) and combined into a “technology” super-item.

**Table 4.** Item fit statistics and parameter values for items in the mitoVISION-IQ.

| Scales and Items | Location (logits) | Standard Error | Fit Residual | χ<sup>2</sup> probability |
|---|---|---|---|---|
| **‘Visual Functioning’** (10 items) |  |  |  |  |
| 1. Opening packaging, e.g. food | -1.053 | 0.097 | 0.479 | .573 |
| 2. Getting about outdoors in familiar environments | -0.950 | 0.109 | -0.161 | .233 |
| 3. Picking and matching clothes of different colours | -0.643 | 0.096 | 0.690 | .322 |
| 4. Looking after your appearance, e.g. grooming, shaving, or makeup | -0.154 | 0.103 | -0.472 | .089 |
| 5. Taking extra care when crossing the street | 0.208 | 0.104 | 0.592 | .286 |
| ‘Technology’ super-item:<br>6. Using a computer<br>7. Watching and enjoying programmes on TV | 0.516 | 0.080 | 1.234 | .275 |
| 8. Getting about in unfamiliar environments | 0.646 | 0.115 | -0.464 | .419 |
| 9. Reading a menu | 0.693 | 0.115 | 0.056 | .575 |
| 10. Shopping in a store | 0.738 | 0.118 | -1.144 | .110 |
| ‘Social Functioning’ (7 items) |  |  |  |  |
| 1. Your ability to educate yourself, study, or take part in training | -0.393 | 0.114 | -0.067 | .653 |
| 2. Fulfilling your roles and duties at work or at home | -0.317 | 0.124 | -0.247 | .759 |
| 3. Taking part in social activities | -0.279 | 0.117 | -0.298 | .563 |
| 4. Interacting with strangers | -0.181 | 0.110 | 0.323 | .852 |
| 5. Felt like you were missing out | -0.154 | 0.107 | 0.073 | .176 |
| 6. Needed help from others | 0.269 | 0.123 | 1.040 | .930 |
| 7. Recognising faces or facial expressions | 1.055 | 0.131 | -0.715 | .055 |
| ‘Mental Wellbeing’ (6 items) |  |  |  |  |
| 1. Felt guilty | -0.881 | 0.113 | -0.843 | .075 |
| 2. Felt embarrassed asking for help | 0.114 | 0.110 | 0.752 | .908 |
| 3. Felt like you were a burden | 0.177 | 0.117 | 0.379 | .548 |
| 4. Felt worried about coping with everyday life | 0.259 | 0.116 | 0.309 | .510 |
| ‘Withdrawn’ super-item:<br>5. Felt sad or low<br>6. Felt lonely or isolated | 0.330 | 0.077 | -0.524 | .242 |

The Visual Functioning scale includes one super-item comprising two items; the Social Functioning scale has no super-items; and the Mental Wellbeing scale includes one super-item comprising two items. Item-level χ<sup>2</sup> probabilities are unadjusted; statistical significance was assessed using a Bonferroni-adjusted threshold.

The final Visual Functioning scale comprised 10 items, including the “technology” super-item representing two locally dependent items. It showed good fit to the Rasch model (χ²(18)=23.5, P=.17) and was unidimensional, with 1.85% of paired t-tests significant at P<.05. Four items exhibited disordered thresholds, but no items showed misfit or DIF. Potential local dependency was identified between “looking after your appearance” and “picking and matching clothes” (Q3 = 0.102, exceeding the criterion of 0.087). Targeting was slightly off-centre (mean person location −0.59 [SD 1.34] logits) (Figure 3A); floor and ceiling effects were 1.8% and 1.2%, respectively. PSI was 0.85. Item fit statistics and parameter estimates are presented in Table 4.

**Figure 3.**
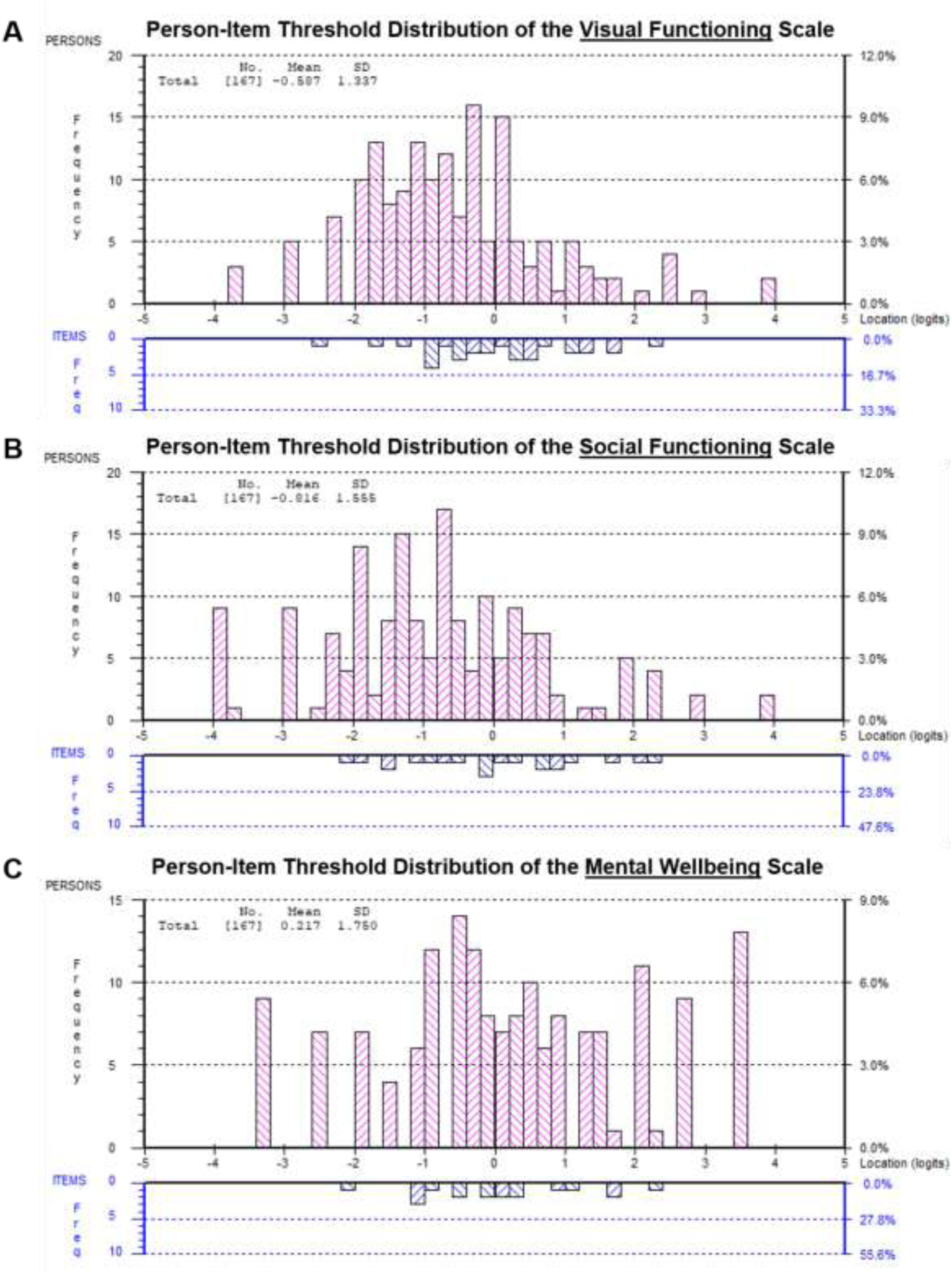
Person-item threshold distribution maps for the three mitoVISION-IQ scales. The mitoVISION-IQ comprises three unidimensional scales: Visual Functioning (A), Social Functioning (B), and Mental Wellbeing (C). In each panel, blocks in the upper part of the chart represent groups of participants across the continuum of the relevant construct (logits); blocks in the lower part represent item-threshold locations and their distribution.

##### Social Functioning scale

The Social Functioning scale comprised seven items from the original social health domain (Table 4). It showed good fit to the Rasch model (χ²(14)=12.3, P=.58) and was unidimensional, with 4.52% of paired t-tests significant at P<.05. No items showed misfit, DIF, or disordered response thresholds. Three pairwise local dependencies were identified as exceeding the criterion of 0.036: “interacting with strangers” and “recognising faces and facial expressions” (Q3 = 0.131); “your ability to educate yourself, study, or take part in training” and “fulfilling your roles and duties at work or at home” (Q3 = 0.129); and “needed help from others” and “felt like you were missing out” (Q3 = 0.090). All items were retained because each was considered to represent a distinct construct. Targeting was slightly off-centre, with a mean person location of −0.82 [SD 1.55] logits (Figure 3B); floor and ceiling effects were 6.0% and 1.2%, respectively. PSI was 0.82.

##### Mental Wellbeing scale

The initial Mental Wellbeing scale comprised eight items from the original mental health domain, excluding “felt like you were missing out”, which was assigned to Social Functioning (Table 4). Initial fit was poor (χ²(16)=42.6, P<.001), although the scale was unidimensional. “Felt worried about your financial situation” showed misfit, and “felt guilty” showed disordered response thresholds. Two pairs of items showed potential local dependency by exceeding the criterion of 0.070: “felt embarrassed” with “felt embarrassed asking for help” (Q3 = 0.187), and “felt sad or low” with “felt lonely or isolated” (Q3 = 0.296).

After removal of the misfitting financial-worry item, “felt embarrassed” was also removed. Although participants considered embarrassment relevant during cognitive debriefing (Supplementary File 1), this item covered a broad range of circumstances and was less specifically related to visual impairment than “felt embarrassed asking for help”, which was retained. The items “felt sad or low” and “felt lonely or isolated” were retained together as a super-item. Following discussion with the patient advisory group, they were considered related but distinct concepts reflecting emotional wellbeing and social isolation, respectively.

The revised scale showed good fit (χ²(10)=10.8, P=.38) and remained unidimensional, with 1.80% of paired t-tests significant at P<.05. No items showed misfit or DIF, and no residual local dependency was identified. “Felt guilty” still showed disordered response thresholds. However, we elected not to rescore or collapse response categories in order to preserve a four-level response format. Targeting was reasonably good, with a mean person location of 0.22 [SD 1.75] logits (Figure 3C); floor and ceiling effects were 5.4% and 7.8%, respectively. PSI was 0.82.

Detailed Rasch statistics, including item threshold estimates, residual correlation matrices, and differential item functioning analyses for each scale, are provided in Supplementary File 5.

#### Correlations Between Scales and Visual Acuity

Table 5 presents correlations between the three domain scales and with self-reported better-eye visual acuity. The domain scales were moderately to strongly correlated. Visual acuity data were available for 93 participants and showed a moderate negative correlation with Visual Functioning (r=−0.45, P<.001) and Social Functioning (r=−0.39, P<.001), but not Mental Wellbeing (r=−0.06, P=.59).

**Table 5.** Correlations between the three final mitoVISION-IQ domain scales and self-reported better-eye visual acuity.

|  | Visual Functioning | Social Functioning | Mental Wellbeing | Visual acuity of better eye |
|---|---|---|---|---|
| Visual Functioning |  |  |  |  |
| Social Functioning | 0.83<br>*P* <.001 |  |  |  |
| Mental Wellbeing | 0.51<br>*P* <.001 | 0.68<br>*P* <.001 |  |  |
| Visual acuity of better eye* | -0.45<br>*P* <.001 | -0.39<br>*P* <.001 | -0.06<br>*P* =.59 |  |

Interdomain correlations were calculated using the full study cohort (n=167). Correlations involving self-reported better-eye visual acuity were calculated using participants with available visual acuity data (n=93). Values are Pearson correlation coefficients.

## DISCUSSION

This study describes the development and preliminary psychometric evaluation of mitoVISION-IQ, a disease-specific PROM for people with LHON or DOA. Using concept elicitation, iterative cognitive debriefing, and Rasch analysis, we developed three distinct scales: Visual Functioning, Social Functioning, and Mental Wellbeing. Each demonstrated acceptable fit to the Rasch model, unidimensionality, and reliability. Local dependency was addressed through the use of super-items and removal of conceptual overlap. Several additional pairwise dependencies were retained in the Social Functioning scale because the items represented distinct constructs. No individual item responses required recoding or rescoring.

The three scales reflect the multidimensional impact of inherited optic neuropathy described by participants. Visual impairment affects not only task performance, but also social participation, interpersonal interactions, independence, and emotional wellbeing. The strong correlation between Visual Functioning and Social Functioning is consistent with the influence of visual disability on participation. In contrast, the lack of a significant association between Mental Wellbeing and visual acuity highlights that visual acuity alone may not capture the psychological or emotional impact of inherited optic neuropathy. The scales should be scored and interpreted separately: their correlations do not establish a single underlying construct, and an overall total score is not supported.

Disease-specific instruments have been developed for inherited retinal disorders, including the Michigan Retinal Degeneration Questionnaire (MRDQ) and the ViSIO-PRO for retinitis pigmentosa and Leber congenital amaurosis [20–22]. These instruments illustrate the value of patient-derived item generation, structured cognitive testing, and psychometric evaluation to develop measures that capture disease-relevant experiences. Patient-involved development of a PROM for retinal detachment has also highlighted the multidimensional impact of ocular disease on emotional wellbeing, social participation, mobility, and daily activities [23]. Unlike generic vision-related quality-of-life questionnaires, mitoVISION-IQ was developed specifically for LHON and DOA and includes social and mental wellbeing constructs alongside visual functioning.

PROM development in rare diseases is challenging because of small patient populations, phenotypic heterogeneity, and difficulties undertaking large-scale psychometric validation. A recent systematic review of PROMs in rare and ultra-rare genetic diseases identified substantial gaps in the evidence supporting their measurement properties [24]. Development of mitoVISION-IQ through specialist clinics and with the support of patient organisations, followed by preliminary evaluation in an international cohort, provides an approach to addressing these challenges. Nevertheless, independent evaluation in populations with different disease characteristics and stages of visual impairment will be required to establish its measurement properties and generalisability.

Several limitations should be considered. Recruitment through specialist clinics and patient organisations may have introduced selection bias. Visual acuity was self-reported and available for only 93 participants, limiting the precision and generalisability of the correlation analyses. The cohort predominantly comprised people with long-standing visual loss, which may limit applicability to early disease. Some items were sensitive to environmental or cultural context; “travelling or using public transport” had the highest incomplete-response rate, potentially reflecting differences in transport infrastructure, driving eligibility, and accessibility. Cross-cultural validity was not formally assessed.

Strengths include the qualitative development process, iterative cognitive debriefing, engagement with a patient advisory group, and use of Rasch measurement theory in an international cohort. The final scales demonstrated acceptable model fit and reliability without recoding or rescoring individual items. The use of super-items to account for local dependency allowed conceptually related items to be retained within the measurement model.

Following completion of the psychometric evaluation, mitoVISION-IQ was further refined into a subsequent candidate version (v2.2; Supplementary File 3) after additional consultation with the patient advisory group. This included reinstating the item “Felt frustrated or annoyed” and making wording adjustments to improve clarity and consistency. The frustration item had previously been excluded during cognitive debriefing because of a marked floor effect and uncertainty about whether responses related specifically to visual impairment. Its reinstatement reflects further consideration of the content of the Mental Wellbeing domain. Version 2.2 differs from the 23-item configuration evaluated in this study, and its measurement properties require further evaluation. Administration instructions are provided in Supplementary File 4, and a scoring calculator for deriving domain-level Rasch person estimates is under development. mitoVISION-IQ is copyright of the University of Cambridge; requests to use it should be made to the corresponding author.

Further evaluation should address test–retest reliability, measurement error, responsiveness, and convergent validity against other vision-related quality of life measures, such as the NEI-VFQ-25. Prospective studies should incorporate standardised visual function testing and formal cross-cultural validation. The two items modified after the third cognitive-debriefing round were not re-tested, and this should be considered when interpreting evidence for comprehensibility. Although the QQ-10 free-text responses provided an opportunity for participants to identify potentially missing concepts, they do not replace a formal assessment of content validity.

## CONCLUSION

The Cambridge mitoVISION-IQ is a patient-derived, disease-specific PROM for people with LHON or DOA. Preliminary Rasch analysis supports three distinct domain scales: Visual Functioning, Social Functioning, and Mental Wellbeing. The scales demonstrate acceptable Rasch-based measurement properties, but further evaluation of reliability, validity, responsiveness, and cross-cultural performance is required. The three domains should be reported separately; a single overall score is not supported.

## Data Availability Statement

The de-identified data supporting the findings of this study are available from the corresponding author upon reasonable request, subject to applicable ethical and institutional requirements.

## ACKNOWLEDGEMENTS

The authors would like to acknowledge the support of Lissa Poincenot (LHON Collective), Chris and Malinda Marsh (LHON Collective), Teresa Steinmann (ADOA Association), Sander Dikhoff and Hedy Smit (Cure ADOA Foundation) for their support of the study, including assistance with development of the semi-structured interview guide, providing feedback on the questionnaire layout and design, and encouraging members of their respective organisations to complete the mitoVISION-IQ. B.S.C. is supported by a Senior Clinical Research Fellowship (2433 SCF) from the Neurological Foundation (New Zealand). P.Y-W-M is supported by an Advanced Fellowship Award (NIHR301696) from the UK National Institute for Health and Care Research (NIHR). P.Y-W-M also receives funding from the Rosetrees Trust (PGL23/100048), Fight for Sight (UK), the Isaac Newton Trust (UK), Moorfields Eye Charity (GR001376), the Addenbrooke’s Charitable Trust, the National Eye Research Centre (UK), the International Foundation for Optic Nerve Disease (IFOND), the NIHR as part of the Rare Diseases Translational Research Collaboration, the NIHR Cambridge Biomedical Research Centre (NIHR203312), and the NIHR Biomedical Research Centre based at Moorfields Eye Hospital NHS Foundation Trust and UCL Institute of Ophthalmology (NIHR203322). This research was supported by LifeArc under grant no. 10748. LifeArc is a charity registered in England and Wales under no. 1015243 and in Scotland under no. SC037861. The views expressed are those of the author(s) and not necessarily those of the NHS, the NIHR or the Department of Health and Social Care.

