## Supplementary File 1 for "Development of the Cambridge Mitochondrial Visual Impairment - Inherited Optic Neuropathy Impact Questionnaire (mitoVISION-IQ)"

### Supplementary File 1. Item tracking matrix summarising feedback during each round of cognitive interviews to assess ease of understanding (U), clarity of meaning (C), and perceived relevance (R) as a measure of quality of life

| Items | Feedback from Interviews 1-5 | Feedback from Interviews 6-10 | Feedback from Interviews 11-15 | Final Items |
| --- | --- | --- | --- | --- |
| Looking after your appearance, e.g. face, hair, clothing etc | U 5/5; C 4/5; R 5/5<br>Respondents focused on grooming, applying make-up, and shaving. Clothing reported to be less difficult compared to grooming. Respondents reported the more difficult task.<br>**→ Changed to ‘Looking after your appearance, e.g. grooming, shaving, or make-up’** | U 5/5; C 5/5; R 5/5<br>Male respondents focused on shaving facial hair, while female respondents focused on make-up. Respondents who felt that their appearance was less important or not important, responded “Not at all”. | U 5/5; C 5/5; R 5/5<br>Responses consistent with previous rounds. One respondent discussed cutting nails as part of grooming. | Looking after your appearance, e.g. grooming, shaving, or makeup |
| Looking after yourself, e.g. washing and dressing | U 5/5; C 4/5; R 0/5<br>Respondents reported that bathing and dressing themselves were not particularly difficult or relevant. Not reliant on vision<br>**→ Removed – not relevant** | | | |
| Picking out and matching clothes | U 4/5; C 4/5; R 4/5<br>Respondents focused on picking outfits that were acceptable, e.g. making sure socks match, or no clashing colours or prints. Some respondents discussed sorting laundry, specifically matching items that come in pairs, e.g. socks of different colours/patterns<br>**→ Changed to ‘Picking and matching clothes of different colours’** | U 5/5; C 5/5; R 4/5<br>Responses consistent with previous round. One respondent stated that the item was not relevant as they only dressed themselves in clothes of a certain colour to avoid having to pick and match clothes. In this situation, they responded ‘Not at all’. | U 5/5; C 5/5; R 5/5<br>Responses consistent with previous rounds. Respondents discussed selecting their outfit and making sure socks were matching and/or packing away laundry and making sure pairs of items such as socks were matching. | Picking and matching clothes of different colours |
| Looking after your clothes, e.g. laundry | U 5/5; C 3/5; R 0/5<br>Respondents discussed how they did their laundry and reported that it was not particularly difficult or relevant. Some discussion about matching socks and folding laundry.<br>**→ Removed – not relevant** | | | |
| Opening packaging, e.g. food | U 5/5; C 4/5; R 4/5<br>Respondents focused on opening and reading food and beverage packaging, e.g. instructions for frozen meals, milk bottles and expiration dates, condiment sachets or items with tear strips. | U 5/5; C 5/5; R 5/5<br>Responses consistent with previous round, with respondents discussing opening and reading food packaging. | U 5/5; C 5/5; R 4/5<br>Responses consistent with previous rounds. | Opening packaging, e.g. food |

| Items | Feedback from Interviews 1-5 | Feedback from Interviews 6-10 | Feedback from Interviews 11-15 | Final Items |
| --- | --- | --- | --- | --- |
| Making yourself a hot drink | U 5/5; C 5/5; R 2/5<br>Respondents discussed using an electric kettle to boil water and make a cup of tea or coffee. All responses were ‘Not at all’. | U 5/5; C 5/5; R 2/5<br>Responses consistent with previous rounds. Some variability in responses due to different ways of boiling water: electric jug or in the microwave. All responses were either ‘Not at all’ or ‘A little’. | U 5/5; C 5/5; R 2/5<br>Responses consistent with previous rounds. Only two respondents had to heat water on a stove and gave differing responses.<br>→ **Removed – ceiling effect and relevancy; 13/15 responses were ‘Not at all’. Responses dependent on method of boiling water.** | |
| Making yourself a snack | U 5/5; C 3/5; R 2/5<br>Respondents discussed the snacks they consumed, usually requiring minimal preparation or ready to eat. Meal preparation was mentioned by all respondents as being more relevant.<br>→ **Changed to ‘Preparing a meal for yourself’** | U 5/5; C 4/5; R 5/5<br>Some respondents discussed preparing a hot home-cooked meal from scratch, while others discussed the ease of microwave or ready-to-eat meals. Meals cooked from scratch tended to be more challenging.<br>→ **Changed to ‘Preparing yourself a meal from scratch’** | U 5/5; C 5/5; R 5/5<br>Respondents discussed preparing various meals for themselves and their families. Younger respondents and those who didn’t prepare the family meal, discussed preparing something simple if they were hungry, e.g a sandwich or scrambled eggs. | Preparing yourself a meal from scratch |
| Washing dishes | U 5/5; C 5/5; R 0/5<br>Respondents discussed washing dishes by hand or using dishwasher. Link to visual impairment not clear.<br>→ **Removed – not relevant** | | | |
| Feeding yourself, e.g. eating, drinking, using cutlery | U 5/5; C 5/5; R 2/5<br>Respondents focused on using cutlery to eat and avoiding making a mess (embarrassing). Only 1 respondent spoke about figuring out what was on the plate. Respondents discussed feeding themselves as important, but not relevant to QoL. | U 5/5; C 4/5; R 2/5<br>Responses consistent with previous round. Respondents focused on using cutlery to eat. Only two respondents discussed using cutlery and figuring out what was on the plate.<br>→ **Removed – ceiling effect. 9/10 responses were ‘Not at all’** | | |
| Watching and enjoying programmes on TV | U 5/5; C 5/5; R 5/5<br>Respondents discussed watching TV and difficulties with keeping track of the action due to difficulties with subtitles or following visual cues. Also discussion about following football on TV. | U 5/5; C 4/5; R 4/5<br>Responses consistent with previous round, with 1 respondent wanting clarification about viewing distance from television and the programme and 1 respondent stating that they don’t own a TV. | U 5/5; C 5/5; R 5/5<br>Responses consistent with previous rounds. | Watching and enjoying programmes on TV |
| Getting about outdoors in familiar environments | U 5/5; C 5/5; R 4/5<br>Respondents discussed navigating locally, e.g. to work, shops, and using public transport in familiar places. | U 5/5; C 5/5; R 5/5<br>Responses consistent with previous round. | U 5/5; C 5/5; R 5/5<br>Responses consistent with previous rounds. | Getting about outdoors in familiar environments |

| Items | Feedback from Interviews 1-5 | Feedback from Interviews 6-10 | Feedback from Interviews 11-15 | Final Items |
| --- | --- | --- | --- | --- |
| Getting about outdoors in unfamiliar environments | U 5/5; C 5/5; R 5/5<br>Respondents focused on travelling to another town or city, or somewhere they have never been before locally. All respondents assumed that they were travelling by themselves. | U 5/5; C 4/5; R 5/5<br>Some respondents discussed staying locally but recalling instances where they had go travel to an unfamiliar place in the last month. One respondent focused on ‘outdoors’, assuming this to be mean natural outdoor environments, e.g. parks.<br>→ **Changed to ‘Getting about in unfamiliar environments”** | U 5/5; C 5/5; R 5/5<br>Responses consistent with previous rounds. Respondents discussed travelling to an unfamiliar town or city, or somewhere they were less familiar with locally. Discussion about finding the right street or building and navigating confidently on their own. | Getting about in unfamiliar environments |
| Travelling or using public transport | U 5/5; C 5/5; R 5/5<br>Respondents discussed checking the timetable, getting onto the correct the bus/train, and getting off at the right stop. Some respondents described feeling embarrassed waving down the wrong bus or asking others to assist with getting off at the right stop (easier if it was a train). Discussion about travelling alone or with someone else. | U 5/5; C 5/5; R 5/5<br>Responses consistent with previous round. | U 5/5; C 5/5; R 5/5<br>Responses consistent with previous round. | Travelling or using public transport |
| Moving around in your home | U 5/5; C 4/5; R 0/5<br>None of the respondents had any difficulty. Respondents stated that mobility at home was not relevant.<br>→ **Removed – not relevant** | | | |
| Travelling alone | U 5/5; C 1/5; R 1/5<br>Ambiguous item, which overlapped with previous items. Respondents discussed travelling alone on public transport into familiar and unfamiliar environments.<br>→ **Removed – ambiguous item** | | | |
| Walking on uneven ground | U 5/5; C 1/5; R 0/5<br>Respondents had to think about environments where the ground was uneven.<br>→ **Removed - not relevant** | | | |
| Crossing the street | U 5/5; C 3/5; R 4/5<br>Respondents discussed how busy the street was, whether there was a crossing available, and if they were alone. Two respondents discussed having to be extra careful when crossing the street. Respondents discussed fear of getting hit by a car or bicycle. | U 5/5; C 3/5; R 5/5<br>Respondents discussed needing to take extra care to cross the street safely rather than having difficulty crossing the street. Responses also consistent with previous round regarding methods of crossing the street. | U 5/5; C 4/5; R 5/5<br>Responses consistent with previous round – focus on being extra careful or taking extra care when crossing the street.<br>→ **Changed to ‘Taking extra care when crossing the street’** | Taking extra care when crossing the street |

| Items | Feedback from Interviews 1-5 | Feedback from Interviews 6-10 | Feedback from Interviews 11-15 | Final Items |
| --- | --- | --- | --- | --- |
| Going down steps, stairs, or kerbs | U 5/5; C 5/5; R 4/5<br>Steps and stairs were often considered together, while kerbs were discussed with crossing the street or footpath mobility<br>→ **Changed to ‘Going down steps or stairs’** | U 5/5; C 3/5; R 4/5<br>Respondents discussed needing to take extra care when walking down steps or stairs to avoid tripping or falling, rather than steps or stairs causing difficulty<br>→ **Changed to ‘Taking extra care when going down steps or stairs’** | U 5/5; C 5/5; R 5/5<br>Responses consistent with previous round. | Taking extra care when going down steps or stairs |
| Worried about accidentally bumping into people or objects to the side | U 5/5; C 5/5; R 3/5<br>Respondents discussed accidentally (physically) bumping into others in crowded places or on narrow footpath. Respondents did not really worry, even if they bumped into someone or something. Respondents stated that to avoid bumping into people or objects, they would usually be accompanied by someone else, use a cane, or visual aid when in public | U 5/5; C 5/5; R 3/5<br>Responses consistent with previous round. Respondents were not particularly worried about accidentally bumping into things. Respondents had to think about situations when they last bumped into someone/ something. | U 5/5; C 5/5; R 2/5<br>Responses consistent with previous rounds.<br>→ **Removed – ceiling effect and questionable relevancy: 13/15 responses were ‘Not at all’** | |
| Your general safety when outside of your home | U 4/5; C 2/5; R 3/5<br>Respondents considered a variety of real or imagined scenarios where their safety might be threatened. Mobility hazards outside the home discussed again by some respondents<br>→ **Removed – ambiguous item** | | | |
| Your general safety getting around at home | U 5/5; C 5/5; R 0/5<br>Although mobility at home was sometimes difficult due to vision, respondents did not believe that general safety was impacted<br>→ **Removed – not relevant** | | | |
| Worried about spilling or breaking things | U 5/5; C 5/5; R 3/5<br>Respondents discussed spilling drinks and knocking over glasses, but not being overtly worried about it. Some respondents thought they were clumsy. | U 5/5; C 5/5; R 3/5<br>Responses consistent with previous round. Clarification required about whether clumsiness or visual impairment was the cause of spilling or breaking things. | U 5/5; C 5/5; R 3/5<br>Responses consistent with previous rounds.<br>→ **Removed – ceiling effect and questionable relevancy: 13/15 responses were ‘Not at all’** | |
| Worried about burning or scalding yourself | U 5/5; C 3/5; R 3/5<br>Respondents spoke about using electric kettles and electric or induction cooktops and being careful with hot water faucet. Most stated that their level of worry was not altered by visual impairment. | U 5/5; C 2/5; R 1/5<br>Responses consistent with previous round. Respondents spoke about taking extra care to avoid burning or scalding themselves.<br>→ **Removed – ceiling effect and questionable relevancy: 9/10 responses were ‘Not at all’** | | |

| Items | Feedback from Interviews 1-5 | Feedback from Interviews 6-10 | Feedback from Interviews 11-15 | Final Items |
| --- | --- | --- | --- | --- |
| Worried about having a fall | U 5/5; C 3/5; R 1/5<br>Respondents spoke about instances where they had a fall or a near-miss fall. Despite this, most respondents stated that ‘worrying’ about having a fall was not something they thought about.<br>**→ Removed – not relevant** | | | |
| Worried about being knocked down by a car or bicycle | U 5/5; C 3/5; R 1/5<br>Respondents acknowledged that they understood how visual impairment might increase their worry about being knocked over. However, most respondents did not believe that they worried more about it as they took extra care when crossing the street.<br>**→ Removed – not relevant and better assessed by ‘Crossing the street’ item** | | | |
| Handling money | U 5/5; C 1/5; R 0/5<br>Nearly all respondents reported that they rarely handled coins and notes. Respondents discussed different ways of ‘handling’ money, including online shopping and using a card.<br>**→ Removed – not relevant** | | | |
| Getting access to information that you need | U 4/5; C 3/5; R 4/5<br>Respondents discussed the ways that they could access information that they were seeking, e.g. bus or train timetable. Most respondents discussed using a computer to look for information. Some respondents were confused by the item and discussed how difficult it was to get information about their diagnosis. | U 5/5; C 2/5; R 4/5<br>Responses consistent with previous round. Respondents discussed using a computer or phone to access public transport timetables and/or news. Some respondents commented on the item as potentially being a question assessing access to visual aids/adaptations. | U 4/5; C 2/5; R 3/5<br>Responses consistent with previous round. Computer and mobile phone use were discussed. Some confusion about what kind of information was needed, with many focusing on getting up-to-date information about their diagnosis.<br>**→ Removed – item not clear. All respondents discussed using a computer to search for information and difficulties unrelated to vision** | |
| Using a computer | U 5/5; C 5/5; R 5/5<br>Discussion about using a computer at home or at work, with or without aids and built-in adaptations, e.g. screen reader and text-to-voice functions. | U 5/5; C 5/5; R 5/5<br>Responses consistent with previous round. | U 5/5; C 5/5; R 5/5<br>Responses consistent with previous round. | Using a computer |

| Items | Feedback from Interviews 1-5 | Feedback from Interviews 6-10 | Feedback from Interviews 11-15 | Final Items |
| --- | --- | --- | --- | --- |
| Shopping | U 5/5; C 3/5; R 4/5<br>Most respondents discussed grocery/food shopping. Younger respondents stated that they did not do the grocery shopping at home. Respondents discussed online shopping (using a computer) and shopping in-store. Online grocery shopping was discussed as being less difficult, due to previously saved items.<br>→ **Changed to ‘Shopping in a store’** | U 5/5; C 5/5; R 5/5<br>Respondents focused on grocery shopping in-store, and difficulties with finding products and reading prices and product information. Two respondents discussed clothes shopping and difficulties with finding products and reading size tags and price tags. | U 5/5; C 5/5; R 5/5<br>Responses consistent with previous round, with most respondents focusing on grocery shopping (usually accompanied by a family member) and 1 respondent discussing clothes shopping. | Shopping in a store |
| Taking part in sports activities | U 5/5; C 2/5; R 1/5<br>Few respondents reported that they took part in a sport. Some participants wanted clarification whether certain activities were considered sports activities, e.g. being part of a fitness group. Most participants thought that the item might be relevant, but not relevant to them.<br>→ **Removed – not relevant** | | | |
| Taking part in recreational activities | U 4/5; C 2/5; R 4/5<br>Respondents were confused about ‘recreational activities’. Some respondents stated that they did not participate in sports, while other respondents wanted clarification whether certain activities were considered ‘recreational’. Respondents often focused on social activities that included interactions with others, e.g. watching football, being part of a fitness group<br>→ **Changed to ‘Taking part in social activities’** | U 5/5; C 4/5; R 5/5<br>Respondents focused on interactions with others (mainly friends, families, or colleagues) in a social setting, e.g. watching football, going to the pub or a café, trail walking, or a hobby group. Although the activities varied, all respondents were able to identify social activities and identified different challenges relating to completing the activity and socialising with others. | U 5/5; C 5/5; R 5/5<br>Responses consistent with previous round. | Taking part in social activities |
| Bothered by glare or light sensitivity | U 5/5; C 5/5; R 4/5<br>Respondents discussed discomfort being in sunlight, when looking at a bright screen, and car headlights at night. | U 5/5; C 5/5; R 5/5<br>Responses consistent with previous round. | U 5/5; C 5/5; R 5/5<br>Responses consistent with previous rounds. | Bothered by glare or light sensitivity |
| Bothered by non-visual symptoms related to your condition, e.g. headache, muscle pain, hearing loss, fatigue | U 3/5; C 1/5; R 2/5<br>Confusion about which symptoms are attributable to their condition.<br>→ **Removed – ambiguous item that was not relevant to all participants** | | | |

| Items | Feedback from Interviews 1-5 | Feedback from Interviews 6-10 | Feedback from Interviews 11-15 | Final Items |
| --- | --- | --- | --- | --- |
| Going out for a meal | U 5/5; C 3/5; R 5/5<br>Respondents discussed the steps they took to go out for a meal. Difficulties with travel and transportation were not factored into their decision-making. The cognitive process focused on difficulties reading a menu or menu board, recognising the person they were meeting (if travelling alone), and navigating in a busy restaurant.<br>→ **Changed to ‘Reading a menu’** | U 5/5; C 5/5; R 4/5<br>Respondents discussed different types of menus they had to read including printed menus, menu boards, and online menu for Deliveroo/Uber Eats. Some respondents discussed looking up the menu at home to avoid the hassle of having to read a menu in the restaurant/store. One respondent stated that they tended to stick with the same item orders at their local restaurant or take-out. | U 5/5; C 5/5; R 5/5<br>Responses consistent with previous round, with 4/5 respondents focusing on printed menus and menu boards at a restaurant or takeaway. | Reading a menu |
| Stayed at home because of your eyesight | U 3/5; C 3/5; R 1/5<br>Some respondents were not sure of the item’s relevance, stating that they generally preferred to stay at home. Other participants focused on a lack of public transport or expensive taxis causing disability.<br>→ **Removed – ambiguous item** | | | |
| Dealing with strangers | U 2/5; C 3/5; R 3/5<br>Respondents were confused about the context of the item but acknowledged that interactions with strangers was an important item. The word ‘dealing’ implied a negative or hostile interaction.<br>→ **Changed to ‘Interacting with strangers’** | U 5/5; C 4/5; R 5/5<br>Respondents discussed situations where they would have to interact with a stranger in a social setting or generally with members of the public, e.g. in a shop. Respondents discussed difficulties with body language, facial expressions, and understanding the stranger (if it was difficult to hear them). Some respondents also discussed how comfortable they felt disclosing their visual impairment. | U 5/5; C 5/5; R 5/5<br>Responses consistent with previous round. | Interacting with strangers |
| Recognising people you know | U 5/5; C 2/5; R 5/5<br>Respondents were confused about the context of the item, e.g. recognising someone on the street or across a room, as the context would determine the difficulty of recognising someone. Respondents discussed using other clues such as someone’s build or the sound of their voice, due to difficulty recognising faces.<br>→ **Changed to ‘Recognising faces’** | U 5/5; C 4/5; R 5/5<br>Responses consistent with previous round. Respondents discussed recognising faces in social settings. Some variability in level of difficulty depending on the context, e.g. meeting someone on the street waving at them or someone from across the room. Respondents also spoke facial expressions and importance of visual social cues.<br>→ **Changed to ‘Recognising faces and facial expressions’** | U 5/5; C 5/5; R 5/5<br>Discussion centred around importance of recognising faces and being able to interpret facial expressions in social interactions. | Recognising faces or facial expressions |

| Items | Feedback from Interviews 1-5 | Feedback from Interviews 6-10 | Feedback from Interviews 11-15 | Final Items |
| --- | --- | --- | --- | --- |
| Making new friends | U 4/5; C 4/5; R 2/5<br>Some respondents reported that making new friends was not something they were interested in doing. Most respondents had to imagine a scenario or situation where they had to interact with someone in a social context, taking into consideration challenges with recognising faces and facial expression and explaining to someone about their visual impairment. | U 5/5; C 4/5; R 2/5<br>Responses consistent with previous round. Some respondents not interested in making new friends. Opportunities to make new friends also infrequent.<br>→ **Removed – not relevant. All adult respondents stated that making friends was not something they were interested in doing** | | |
| Difficulty fulfilling my roles and duties at work or at home, e.g. chores or being a parent | U 5/5; C 3/5; R 3/5<br>Example of ‘chores or being a parent’ was confusing for respondents.<br>Respondents in employment spoke about their responsibilities at work. Those in retirement or not in employment discussed duties at home e.g. caring for others, keeping the house tidy.<br>→ **Changed to ‘Difficulty fulfilling my roles and duties at work or at home’** | U 4/5; C 4/5; R 4/5<br>Respondents who were working, discussed their responsibilities at work and ability to attend to them. Respondents also spoke about duties at home, including chores. Some respondents reported that tasks at work were more difficult than tasks at home. One respondent, who was still studying, didn’t have any specific duties at home and required additional clarification. | U 5/5; C 5/5; R 4/5<br>Responses consistent with previous round, with most respondents focusing on responsibilities at work (which are more difficult). For respondents not working, the responses focused on duties at home. | Fulfilling your roles and duties at work or at home |
| Felt your eyesight interfered with your employment opportunities | U 4/5; C 4/5; R 1/5<br>Not all respondents were presently seeking employment.<br>Respondents did not consider work promotions and other opportunities to be related to this item.<br>→ **Removed – ambiguous and not relevant** | | | |
| Felt your eyesight interfered with your opportunity to educate yourself or study | U 5/5; C 3/5; R 3/5<br>Respondents still in education or training were able to describe impact of vision on their ability to study. Respondents currently working spoke about workplace training or upskilling. Some respondents spoke about learning a new hobby or studying for leisure purposes. The term ‘opportunity’ was confusing for respondents, who simply discussed their current level of difficulty.<br>→ **Changed to ‘Your ability to educate yourself, study, or take part in training’** | U 5/5; C 5/5; R 4/5<br>Respondents in education or training discussed their ability to study. Other respondents focused on mandatory work-related training or learning a new skill(s) at work or at home. | U 5/5; C 5/5; R 5/5<br>Responses consistent with previous round. | Your ability to educate yourself, study, or take part in training |

| Items | Feedback from Interviews 1-5 | Feedback from Interviews 6-10 | Feedback from Interviews 11-15 | Final Items |
| --- | --- | --- | --- | --- |
| Doing activities on my own | U 3/5; C 1/5; R 1/5<br>Respondents stated that the item was vague, and they were unclear about its relevance.<br>→ **Removed – ambiguous item** | | | |
| Felt vulnerable or easy to take advantage of because of your eyesight | U 5/5; C 4/5; R 3/5<br>Respondents discussed situations where they felt they might be vulnerable, e.g. when travelling alone or when using their phone on the street. All responses to the item were ‘Not at all. | U 5/5; C 5/5; R 3/5<br>Responses broadly consistent with previous round. Four respondents stated ‘Not at all’. One respondent discussed an incident recently where they were given the wrong change. | U 5/5; C 5/5; R 3/5<br>Responses consistent with previous round. All responses were ‘Not at all’.<br>→ **Removed – ceiling effect: 14/15 responses were ‘Not at all’** | |
| Felt people treated you the wrong way because of your eyesight | U 5/5; C 1/5; R 1/5<br>Respondents did not focus on vision-related issues and considered being judged or treated differently because of social status, sex, or appearance.<br>Respondents also discussed hidden disability, i.e. no outward clues that they had any trouble with their eyesight.<br>→ **Removed – ambiguous item** | | | |
| Worried you would embarrass yourself or others because of your eyesight | U 5/5; C2/5; R 3/5<br>Respondents discussed situations where they felt embarrassed by their visual impairment. Examples mainly centred around asking for help and having to explain their visual impairment to someone. Respondents struggled to recall any instances where they felt they would embarrass others.<br>→ **Changed to ‘Felt embarrassed asking for help’** | U 5/5; C 5/5; R 4/5<br>Four respondents reported ‘Not at all’, but recognised that in the past they would have been embarrassed asking for help, e.g. asking a stranger for help with bus numbers. One respondent stated that she doesn’t like to ask for help generally. | U 5/5; C 5/5; R 4/5<br>Three respondents also reported ‘Not at all’. Respondents discussed feeling embarrassed when asking for assistance with things that someone of their age would be normally able to do independently and the perception this would create. | Felt embarrassed asking for help |
| Felt your eyesight has interfered with your relationships with your family | U 4/5; C 2/5; R 3/5<br>Respondents approached this item from multiple angles, including situations where they felt like they had to rely more on family members. Some respondents also stated that their interactions with family were positive (i.e vision loss brought them closer to their family), and the negative framing of the item was unhelpful. | U 5/5; C 3/5; R 3/5<br>Respondents discussing both positive and negative interactions with family. Negative interactions included increased reliance on others and guilt that family members had to sacrifice their time. Some respondents spoke about interactions with their dependents, including feelings of guilt. | U 5/5; C 2/5; R 4/5<br>Responses consistent with previous rounds.<br>→ **Removed – ambiguous item, that frames family interactions in a negative way and overlaps with other items including ‘Feeling guilty’ and ‘Needed help from others’** | |

| Items | Feedback from Interviews 1-5 | Feedback from Interviews 6-10 | Feedback from Interviews 11-15 | Final Items |
| --- | --- | --- | --- | --- |
| Felt you needed help from other people because of your eyesight | U4/5; C 4/5; R 5/5<br>Respondents talked about situations where they required the assistance of others and aids or adaptations were not useful, e.g. in the supermarket or when taking public transport. Some respondents pointed out the distinction between feeling like they needed help and asking for help.<br>→ **Changed to ‘Needed help from others (because of your eyesight)’** | U 5/5; C 5/5; R 5/5<br>Responses consistent with previous round. Respondents discussed situations when they needed help from others, generally related to reading. | U 5/5; C 5/5; R 4/5<br>Responses consistent with previous rounds. | Needed help from others (because of your eyesight) |
| Asked for help because of your eyesight | U 4/5; C 2/5; R 3/5<br>Respondents noted that this item overlapped with the preceding item about feeling like they needed help. Respondents discussed reasons why they would or wouldn’t ask for help. Reasons ranged from family or friends anticipating their needs, embarrassment about asking for help, or reluctance to ask for help generally.<br>→ **Removed – responses not directly related to concept being measured and overlaps with ‘Felt you needed help”, “Embarrassment” items, “Relied on other people” items** | | | |
| Relied on other people because of your eyesight | U 5/5; C 5/5; R 2/5<br>Respondents noted that this item measured the same concept as the preceding two items, i.e. dependency.<br>Respondents did not believe that they ‘relied on’ others and felt that the item was quite negative.<br>→ **Removed – overlap with other items which are more relevant** | | | |
| Felt like you were missing out because of your eyesight | U 5/5; C 4/5; R 5/5<br>Respondents discussed activities or events that they missed out on because of their eyesight, e.g. football, computer games, children’s events or milestones. | U 5/5; C 5/5; R 5/5<br>Responses consistent with previous round. Some respondents stated that they didn’t feel they were missing out, while others described missing out on football and school events. | U 5/5; C 5/5; R 5/5<br>Responses consistent with previous rounds. | Felt like you were missing out (because of your eyesight) |

| Items | Feedback from Interviews 1-5 | Feedback from Interviews 6-10 | Feedback from Interviews 11-15 | Final Items |
| --- | --- | --- | --- | --- |
| Felt your eyesight stopped you doing the things you want to do | U 3/5; C 2/5; R 3/5<br>Some confusion about what ‘things’ the item was referring to. Some respondents discussed things that they had stopped, e.g. driving. Other respondents discussed hobbies and activities. Some respondents commented on the negative framing of the question, noting that they did not have any limitations if they had access to appropriate aids or adaptations.<br>→ **Removed – ambiguous item with multiple external reference points; better assessed by specific items exploring specific activities** | | | |
| Felt like you weren’t in control because of your eyesight | U 4/5; C 2/5; R 3/5<br>Some respondents found the intent of the item to be vague: “in control of what?”. Respondents discussed being in control of their own decision-making, including choosing when to ask for help or accept help. Respondents disliked the negative item wording. | U 4/5; C 3/5; R 2/5<br>Some respondents discussed reliance on others leading to feeling that they weren’t in control. However, other respondents discussed choosing to ask for help or accept help as being in control. | U 4/5; C 3/5; R 3/5<br>Responses consistent with previous rounds.<br>→ **Removed – ambiguous item that overlaps with other dependency items (redundancy)** | |
| Felt your eyesight interfered with your life in general | U 4/5; C 0/5; R 3/5<br>Respondents found the item very broad and were unclear about what interferences were being referred to. Some respondents spoke about specific activities, while others focused on missed opportunities or what their life might have been.<br>→ **Removed – ambiguous item** | | | |
| Worried about the future because of your eyesight | U 2/5; C 1/5; R 3/5<br>Sources of worry included vision getting worse, lack of treatment, parental guilt, and worry about employment. A few respondents ignored the ‘eyesight’ anchor, discussing unrelated concerns, e.g. climate change.<br>→ **Removed – ambiguous item** | | | |

| Items | Feedback from Interviews 1-5 | Feedback from Interviews 6-10 | Feedback from Interviews 11-15 | Final Items |
| --- | --- | --- | --- | --- |
| Felt worried about your financial situation because of your eyesight | U 5/5; C 3/5; R 4/5<br>Discussions focused on maintaining employment, specifically ability to continue working with current level of vision. Some respondents discussed mortgage and retirement plans. Respondents required some clarification regarding level of eyesight.<br>**→ Changed to ‘Felt worried about your financial situation’** | U 5/5; C 4/5; R 5/5<br>Responses broadly consistent with previous round. Respondents discussed finding a job, relying on family for money, or difficulty affording transportation to get to work. All responses had a link to eyesight, even with eyesight prompt removed. | U 5/5; C 5/5; R 5/5<br>Responses consistent with previous rounds. | Felt worried about your financial situation |
| Felt embarrassed because of your eyesight | U 5/5; C 5/5; R 5/5<br>Respondents discussed feelings of embarrassment in the context of being judged or treated differently because of their eyesight or having to explain to someone that they had visual impairment. | U 5/5; C 5/5; R 5/5<br>Respondents discussed feelings of embarrassment in the context of not recognising someone on the street or asking for help. One respondent discussed feelings of low self-esteem leading to embarrassment about poor eyesight. | U 5/5; C 5/5; R 5/5<br>Responses consistent with previous rounds. Clarified that embarrassment asking for help was a separate item. Respondents agreed that ‘Felt embarrassed’ was important as a separate item. | Felt embarrassed (because of your eyesight) |
| Felt frustrated or annoyed because of your eyesight | U 5/5; C 3/5; R 3/5<br>Three respondents responded ‘A lot’ to the item, with various explanations. Respondents explained that visual impairment caused frustration or annoyance in all aspects of life, e.g. tasks took longer. Respondents also talked about frustration about giving up driving and public transport being unreliable. Respondents discussed lack of treatment and information causing frustration. | U 5/5; C 3/5; R 3/5<br>Responses consistent with previous round. Four respondents stated ‘A lot’. Respondents discussed many sources of frustration or annoyance, ranging from difficulty with vision-related tasks, to broader issues related to their diagnosis (access to supports, lack of treatments etc).<br>**→ Removed – floor effect (9/10 responses were ‘A lot’); explanation not consistently related to eyesight** | | |
| Felt lonely or isolated because of your eyesight | U 5/5; C 5/5; R 5/5<br>Respondents discussed interactions and support from people who understood them, e.g. friends and family. Respondents discussed situations where they were unable to socialise with others and felt lonely or isolated. | U 5/5; C 5/5; R 5/5<br>Responses consistent with previous round. | U 5/5; C 5/5; R 5/5<br>Responses consistent with previous rounds. | Felt lonely or isolated (because of your eyesight) |
| Felt sad or low because of your eyesight | U 5/5; C 4/5; R 5/5<br>Most respondents recalled a period of low mood or depression after being diagnosed and learning that their vision wouldn’t recover. Some reported instances where they were reminded of the limitations caused by their visual impairment, and this caused them to feel sad or upset. | U 5/5; C 5/5; R 5/5<br>Responses consistent with previous round. | U 5/5; C 5/5; R 5/5<br>Responses consistent with previous rounds. | Felt sad or low (because of your eyesight) |

| Items | Feedback from Interviews 1-5 | Feedback from Interviews 6-10 | Feedback from Interviews 11-15 | Final Items |
| --- | --- | --- | --- | --- |
| Felt worried or concerned about coping with everyday life because of your eyesight | U 5/5; C 5/5; R 5/5<br>Respondents discussed learning to adapt to visual impairment as an important aspect of coping. Most respondents were not particularly concerned about coping with everyday life. Sources of worry or concern centred around not being able to adapt or adjust to changes in vision in the future, i.e. visual prognosis. | U 5/5; C 5/5; R 5/5<br>Responses consistent with previous round. | U 5/5; C 5/5; R 5/5<br>Responses consistent with previous rounds. Some respondents noted that early after their diagnosis they would have had lots of worry/concerns about coping with everyday life, but this is no longer an issue. | Felt worried about coping with everyday life (because of your eyesight) |
| Felt like a nuisance or burden because of your eyesight | U 5/5; C 4/5; R 5/5<br>Respondents reported that they felt like a burden if they had to rely on others. Some discussion about having to bother others for something they would have been able to do independently in the past. Feeling like a burden might be related to others making them feel that way. Respondents understood nuisance and burden to mean the same. | U 5/5; C 5/5; R 5/5<br>Responses consistent with previous round. Respondents discussed feeling like a burden if they had to rely on others for help, even if the person they were relying on was okay providing support. Some respondents discussed changes to social plans because of their eyesight. | U 5/5; C 5/5; R 5/5<br>Responses consistent with previous rounds. Respondents understood nuisance and burden to mean the same thing. Some respondents stated that the item appeared quite negative.<br>→ **Changed to ‘Felt like you were a burden’** | Felt like you were a burden (because of your eyesight) |
| Felt guilty because of your eyesight | U 4/5; C 4/5; R 4/5<br>Respondents discussed guilt as a feeling of having done something wrong or being a disappointment. Respondents with children discussed feeling guilty in the context of not being able to provide for or give their children the same opportunities as others. Respondents also discussed guilt about potentially passing on a mutation to their children. Younger respondents discussed feeling guilty for relying on their family. | U 5/5; C 3/5; R 3/5<br>Responses broadly consistent with previous round. Two respondents stated that the item was not clear enough. Sources of guilt centred around having to rely on others and feeling like they had disappointed someone. Parental guilt also mentioned again. Further probing revealed that ‘need help’, ‘guilty’, ‘embarrassed asking for help’, and ‘feeling like a burden (for relying on others)’ were similar but distinct concepts. | U 5/5; C 4/5; R 4/5<br>Responses consistent with previous rounds. More discussion about the disappointment dimension of guilt, e.g. not recognising a familiar person on the street or not being able to watch their children perform in a school concert. | Felt guilty (because of your eyesight) |
| Felt generally stressed and anxious because of your eyesight | U 4/5; C 1/5; R 2/5<br>Sources of stress or anxiety discussed by respondents were unrelated to vision e.g. factors at work. Respondents that discussed vision-related stress and anxiety tended to be focus on worry about visual prognosis or future.<br>→ **Removed – ambiguous item with multiple reference points** | | | |

C: clarity of meaning; U: ease of assess ease of understanding; R: perceived relevance.
