## Supplementary File 2 for "Development of the Cambridge Mitochondrial Visual Impairment - Inherited Optic Neuropathy Impact Questionnaire (mitoVISION-IQ)"

### Supplementary File 2. Table summarising free-form responses from the QQ-10 questionnaire

| How the questionnaire could be improved* | Important symptoms, problems, or concerns missed | Areas or problems that were over-represented |
| --- | --- | --- |
| Administrative:<br>• Formatting of text and display of response categories<br>• Provision of a voice note<br>• Provision of paper questionnaires<br><br>Item-related improvements:<br>• Items too broad +/- not in-depth or specific enough, needed clarification of specific situations with or without use of aids and adaptations<br>• Provision of space to provide explanation or justification of responses, specifically what aspect of a task is difficult<br>• Provision of space to comment on the use of assistive technology, adaptations, skills, supports, or coping mechanisms<br>• Provision of space to comment on specific problems or new problems<br>• Questionnaire does not address why people feel isolated, left out etc.<br><br>Other clinical information:<br>• Duration of vision loss +/- disability<br>• Types of assistive technology and adaptations utilised<br>• Whether questionnaire self-administered or administered with support<br>• Whether person completing the questionnaire lives on their own or with others<br>• Presence of any concurrent eye conditions<br>• Presence of any concurrent mental health issues | Symptoms:<br>• Physical fatigue +/- eye fatigue<br>• Symptoms of DOA plus: hearing loss, muscle weakness<br>• Dry eye symptoms<br>• Charles Bonnet Syndrome (CBS) +/- visual hallucinations<br><br>Problems<br>• Colour vision (not clothing)<br>• Contrast vision<br>• Night blindness<br>• Reading – books<br>• Computer skills<br>• Transportation – driving, riding a bike<br>• Interacting with friends<br>• Relationships, including romantic relationships<br>• Increased reliance on others<br>• Independence<br>• Things take longer<br>• Not being believed<br>• Difficulty focusing vision<br>• Difficulty sleeping<br>• Difficulty eating<br>• Limitation of employment – ability to travel for work, restricted duties at work<br>• Difficulty doing private or personal things without assistance<br><br>Concerns:<br>• Impact on caregiver<br>• Parenting with visual impairment<br>• Children inheriting mutation +/- developing vision loss<br>• Losing ability to drive<br>• Future – worry about progression of vision loss<br>• Access to individualised education programme or specific supports at school<br>• Lack of medical follow-up after diagnosis | • Items focused on doing things with low vision or visual impairment, but with adaptations no longer reliant on vision<br>• Items focused on what we can’t do, rather than what we can<br>• Items appear to be aimed at people with low vision or who have not become experienced at adapting<br>• No positive questions |
