## Supplementary File 3 for "Development of the Cambridge Mitochondrial Visual Impairment - Inherited Optic Neuropathy Impact Questionnaire (mitoVISION-IQ)"

Inherited optic neuropathies are a group of genetic disorders that include Leber hereditary optic neuropathy (LHON) and autosomal dominant optic atrophy (DOA).

This questionnaire is designed to find out how visual impairment affects different parts of your life.

Please answer each question, thinking about any changes you’ve made or any tools or technology you use to help with your vision, for example glasses or apps. For each question, choose one of these answers: “A lot,” “Sometimes,” “A little,” or “Not at all.” Take as much time as you need to answer each question.

#### SECTION ONE – VISUAL FUNCTIONING

Let’s find out how vision loss caused by LHON or DOA, affects your ability to function.
**In the past month, HOW OFTEN were you bothered by difficulty with:**

| 1. Opening packaging, for example food | **A lot** | **Sometimes** | **A little** | **Not at all** |
| --- | --- | --- | --- | --- |

© 2026 University of Cambridge. All rights reserved. No reuse, reproduction, modification or distribution without prior written permission. Permission requests: py237@cam.ac.uk

**In the past month, HOW OFTEN were you bothered by difficulty with:**

| | | | | |
|---|---|---|---|---|
| 2. Getting about outdoors in familiar environments | **A lot** | **Sometimes** | **A little** | **Not at all** |
| 3. Picking and matching clothes of different colours | **A lot** | **Sometimes** | **A little** | **Not at all** |
| 4. Looking after your appearance, for example grooming, shaving, or makeup | **A lot** | **Sometimes** | **A little** | **Not at all** |
| 5. Taking extra care when crossing the street | **A lot** | **Sometimes** | **A little** | **Not at all** |
| 6. Using a computer | **A lot** | **Sometimes** | **A little** | **Not at all** |
| 7. Watching and enjoying programmes on TV | **A lot** | **Sometimes** | **A little** | **Not at all** |

© 2026 University of Cambridge. All rights reserved. No reuse, reproduction, modification or distribution without prior written permission. Permission requests: py237@cam.ac.uk

**In the past month, HOW OFTEN were you bothered by difficulty with:**

| | | | | |
|---|---|---|---|---|
| 8. Getting about in unfamiliar environments | **A lot** | **Sometimes** | **A little** | **Not at all** |
| 9. Reading a menu | **A lot** | **Sometimes** | **A little** | **Not at all** |
| 10. Shopping in a store | **A lot** | **Sometimes** | **A little** | **Not at all** |

#### SECTION TWO – SOCIAL FUNCTIONING

Let’s move onto how vision loss caused by LHON or DOA affects your ability to socialise or participate. Think about any changes you’ve made or any tools or technology you use to help with your vision.

**In the past month, HOW OFTEN were you bothered by difficulty with:**

| | | | | |
|---|---|---|---|---|
| 11. Educating yourself, studying, or taking part in training | **A lot** | **Sometimes** | **A little** | **Not at all** |

© 2026 University of Cambridge. All rights reserved. No reuse, reproduction, modification or distribution without prior written permission. Permission requests: py237@cam.ac.uk

**In the past month, HOW OFTEN were you bothered by difficulty with:**

| | | | | |
|---|---|---|---|---|
| 12. Completing tasks at work or chores at home | **A lot** | **Sometimes** | **A little** | **Not at all** |
| 13. Taking part in social activities | **A lot** | **Sometimes** | **A little** | **Not at all** |
| 14. Communicating with strangers | **A lot** | **Sometimes** | **A little** | **Not at all** |
| 15. Felt like you were missing out or left behind | **A lot** | **Sometimes** | **A little** | **Not at all** |
| 16. Needed help from others | **A lot** | **Sometimes** | **A little** | **Not at all** |
| 17. Recognising faces or facial expressions | **A lot** | **Sometimes** | **A little** | **Not at all** |

© 2026 University of Cambridge. All rights reserved. No reuse, reproduction, modification or distribution without prior written permission. Permission requests: py237@cam.ac.uk

### SECTION THREE – MENTAL WELLBEING

Finally, let’s move onto how vision loss caused by LHON or DOA affects how you feel. Think about any changes you’ve made or any tools or technology you use to help with your vision.

**In the past month, HOW OFTEN have you**:

| | | | | |
| --- | --- | --- | --- | --- |
| 18. Felt guilty because of your eyesight | **A lot** | **Sometimes** | **A little** | **Not at all** |
| 19. Felt like you were a burden because of your eyesight | **A lot** | **Sometimes** | **A little** | **Not at all** |
| 20. Felt embarrassed asking for help because of your eyesight | **A lot** | **Sometimes** | **A little** | **Not at all** |
| 21. Felt worried about coping with everyday life because of your eyesight | **A lot** | **Sometimes** | **A little** | **Not at all** |

© 2026 University of Cambridge. All rights reserved. No reuse, reproduction, modification or distribution without prior written permission. Permission requests: py237@cam.ac.uk

**In the past month, HOW OFTEN have you**:

| | | | | |
|---|---|---|---|---|
| 22. Felt lonely or isolated because of your eyesight | **A lot** | **Sometimes** | **A little** | **Not at all** |
| 23. Felt sad or low because of your eyesight | **A lot** | **Sometimes** | **A little** | **Not at all** |
| 24. Felt frustrated or annoyed because of your eyesight | **A lot** | **Sometimes** | **A little** | **Not at all** |

**Thank you for completing the questionnaire. Is there anything else you would like your doctor or research team to know about how vision loss from LHON or DOA is affecting you?**

© 2026 University of Cambridge. All rights reserved. No reuse, reproduction, modification or distribution without prior written permission. Permission requests: py237@cam.ac.uk

### Demographic information

| | | | | |
|---|---|---|---|---|
| **Lives in UK** | Yes | No | | |
| **Sex** | Male | Female | Non-Binary / Other | |
| **Age** | <25 years old | 25 – 50 years | >50 years old | |
| **Diagnosis** | LHON<br>(Specify mutation below) | DOA<br>(OPA1 mutation) | | |
| **LHON mutation** | m.11778G>A | m.3460G>A | m.14484T>C | Other (specify) |
| **Duration of visual impairment** | Less than 1 year | Between 1-5 years | More than 5 years | |
| **Visual acuity** | Right eye: | Left eye: | | |

© 2026 University of Cambridge. All rights reserved. No reuse, reproduction, modification or distribution without prior written permission. Permission requests: py237@cam.ac.uk
