## Supplementary File 4 for "Development of the Cambridge Mitochondrial Visual Impairment - Inherited Optic Neuropathy Impact Questionnaire (mitoVISION-IQ)"

### Interviewer Administered Questionnaire

The mitoVISION-IQ has been developed to assess the impact of visual impairment caused by Leber hereditary optic neuropathy and autosomal dominant optic atrophy. The questionnaire can be self-administered or administered by another person.

To reduce administration bias, it is recommended that the same administration method be used at all study visits. In the setting of a clinical study, it is recommended that the same mode of administration is used for each participant at every visit, with the mode recorded. The instructions should be repeated at each visit, even if the participant has used the questionnaire previously.

### *Instructions to read to respondents:*

This questionnaire is designed to find out how visual impairment affects different parts of your life. Please answer each question, thinking about any changes you’ve made or any tools or technology you use to help with your vision, for example glasses or apps.

For each question, choose one of these answers: “A lot,” “Sometimes,” “A little,” or “Not at all.” Take as much time as you need to answer each question.

Let’s start with how vision loss caused by [insert name of condition] affects your ability to function. **In the past month, HOW OFTEN were you bothered by difficulty with the following tasks?**

- *Then go through each item of the ‘Visual Functioning’ section*
- *For items #1, #2, and #3, read out the item, then ask* **“How often were you bothered? “A lot”, “Sometimes”, “A little” or “Not at all”** *and mark or circle the response*
- *From item #4 onwards, read out each item, then state the options:* **“A lot”, “Sometimes”, “A little”, or “Not at all”** *and mark or circle the response*

Let’s move onto how vision loss caused by [insert name of condition] affects your ability to socialise and participate. Think about any changes you’ve made or any tools or technology you use to help with your vision. **In the past month, HOW OFTEN were you bothered by difficulty with the following activities**?

- *Then go through each item of the ‘Social Functioning’ section*
- *For items #11 and #12, read out the item, then ask* **“How often were you bothered? “A lot”, “Sometimes”, “A little”, or “Not at all”** *and mark or circle the response*
- *For items #13 to #16, read out each item, then state the options:* **“A lot”, “Sometimes”, “A little”, or “Not at all”** *and mark or circle the response*
- *For item #17, read out the item, then ask* **“How often were you bothered? “A lot”, “Sometimes”, “A little”, or “Not at all”** *and mark or circle the response*

© 2026 University of Cambridge. All rights reserved. No reuse, reproduction, modification or distribution without prior written permission. Permission requests: py237@cam.ac.uk

Finally, let’s move onto how vision loss caused by [insert name of condition] affects how you feel. Think about any changes you’ve made or any tools or technology you use to help with your vision. **In the past month, HOW OFTEN have you**:

- *Then go through each item of the ‘Mental Wellbeing’ section*
- *For each item, read out the item, then state the options:* **“A lot”, “Sometimes”, “A little”, or “Not at all”** *and mark or circle the response*

We’ve reached the end of the questionnaire. Thank you for completing it. Is there anything else you would like your doctor or research team to know about how vision loss from [insert name of condition] is affecting you?

- *If respondents have additional comments, record them in the box at the end of the questionnaire*

### Frequently Asked Questions:

What do I do if the respondent is unsure how to respond?

- Do not provide interpretation of the question for respondents
- Remind respondents that the focus is to find out how much bother they experience because of difficulties with their vision. Repeat the question and read out the item: **“How often in the past month [were you bothered by difficulty with or felt…]”** and the response options **“A lot”, “Sometimes”, “A little”, or “Not at all”**
- If the respondent is unable to respond, state: “Give your best answer even if you are not sure”

What do I do if the respondent asks whether to respond to the items with or without aids or adaptations?

- Remind respondents to answer depending on whatever is the usual situation for them

What do I do if the respondent wants to provide clarification or comments about their response to an item?

- Record any comments or clarifications in the space below each item

Do I need to read out all response options for every question?

- Yes. However, if the respondent provides a response while the options are being read out, record the response and move onto the next item
- After repeating the response options several times, respondents will be familiar with them and may be able to provide a response without prompting. If the respondent pauses or appears unsure, remind respondents of the options again.

© 2026 University of Cambridge. All rights reserved. No reuse, reproduction, modification or distribution without prior written permission. Permission requests: py237@cam.ac.uk

What do I do if respondents want to provide two options for an item?

- Remind respondents to provide their single best answer

© 2026 University of Cambridge. All rights reserved. No reuse, reproduction, modification or distribution without prior written permission. Permission requests: py237@cam.ac.uk
