## Supplementary File 5 for "Development of the Cambridge Mitochondrial Visual Impairment - Inherited Optic Neuropathy Impact Questionnaire (mitoVISION-IQ)"

### Supplementary File: Rasch Analysis of mitoVISION-IQ

**Supplementary Table S3: Summary Rasch statistics for the pilot 29-item mitoVISION-IQ and the Rasch-refined Visual Functioning, Social Functioning, and Mental Wellbeing Scales**

| Statistic | Pilot mitoVISION-IQ | Visual Functioning | Social Functioning | Mental Wellbeing |
| --- | --- | --- | --- | --- |
| Number of items/testlets | 29 | 10 | 7 | 6 |
| Item–trait interaction $\chi^2$ | 118.26 | 23.48 | 12.28 | 10.76 |
| Degrees of freedom | 58 | 18 | 14 | 10 |
| P-value | <0.001 | 0.17 | 0.58 | 0.38 |
| Mean item residual (SD) | 0.14 (1.64) | 0.09 (0.73) | 0.02 (0.56) | 0.01 (0.67) |
| Mean person residual (SD) | -0.10 (1.32) | -0.20 (0.94) | -0.27 (0.99) | -0.33 (1.09) |
| Mean item location (SD), logits | 0.00 (0.57) | 0.00 (0.72) | 0.00 (0.51) | 0.00 (0.50) |
| Mean person location (SD), logits | -0.38 (1.14) | -0.59 (1.34) | -0.82 (1.55) | 0.22 (1.75) |
| Person Separation Index (PSI) | 0.94 | 0.85 | 0.82 | 0.82 |
| Significant paired t-tests (%) | 27.1 | 1.9 | 4.5 | 1.8 |
| 95% CI for proportion of significant paired t-tests (%) | 23.8 to 30.4 | -0.2 to 5.2 | 1.1 to 7.9 | -1.5 to 5.1 |
| Floor (%) | 0 | 1.8 | 6.0 | 5.4 |
| Ceiling (%) | 0.6 | 1.2 | 1.2 | 7.8 |

### VISUAL FUNCTIONING SCALE

**Supplementary Table S4. Item locations and threshold estimates for the Visual Functioning scale.**

| Item | Code | Location (logits) | Threshold locations (logits) | Threshold Ordering |
| --- | --- | --- | --- | --- |
| 1. Opening packaging, e.g. food | Packaging | -1.053 | -1.753, -0.915, -0.490 | Ordered |
| 2. Getting about outdoors in familiar environments | FamEnv | -0.950 | -2.429, -0.877, 0.454 | Ordered |
| 3. Picking and matching clothes of different colours | Clothes | -0.643 | -1.378, -0.241, -0.310 | **Disordered** |
| 4. Looking after your appearance, e.g. grooming, shaving, or makeup | Appearance | -0.154 | -0.805, −0.967, 1.310 | **Disordered** |
| 5. Taking extra care when crossing the street | Street | 0.208 | -0.145, 0.267, 0.502 | Ordered |
| ‘Technology’ super-item:<br>6. Using a computer<br>7. Watching and enjoying programmes on TV | Technology | 0.516 | -0.560, -0.626, 0.157, 1.153, 1.727, 1.244 | **Disordered** |
| 8. Getting about in unfamiliar environments | UnfamEnv | 0.646 | -0.171, 0.445, 1.665 | Ordered |
| 9. Reading a menu | Menu | 0.693 | 0.654, 0.243, 1.181 | **Disordered** |
| 10. Shopping in a store | Shopping | 0.738 | -0.401, 0.241, 2.373 | Ordered |

**Supplementary Figure S1. Threshold map for the Visual Functioning scale.**

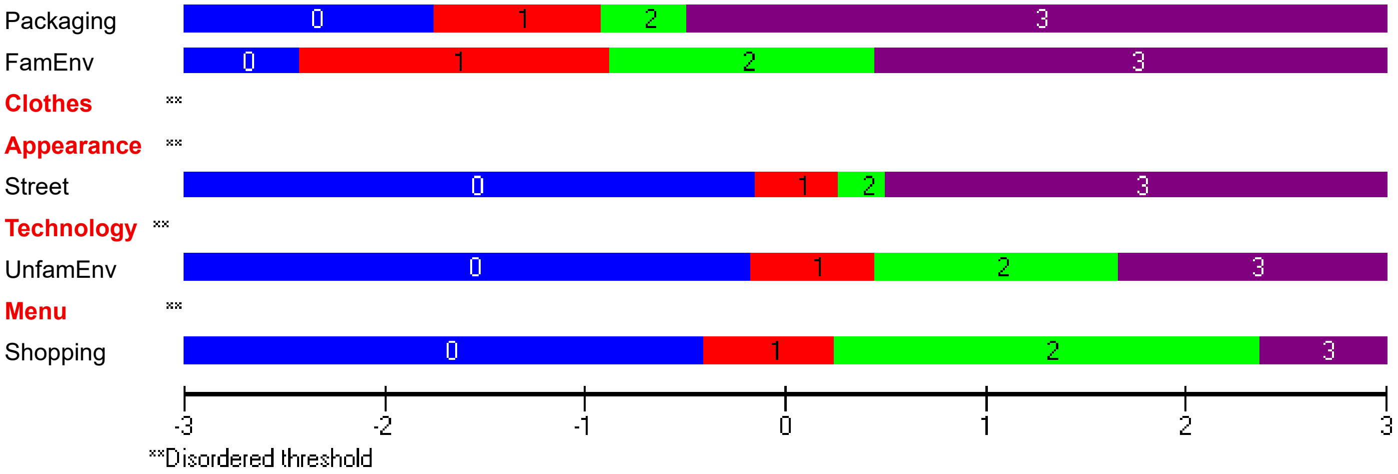

**Supplementary Table S5. Residual correlation matrix for assessing local dependency in the Visual Functioning scale.**

| **Item** | Technology | Appearance | Clothes | Packaging | Menu | UnfamEnv | FamEnv | Street | Shopping |
|---|---|---|---|---|---|---|---|---|---|
| Technology | | | | | | | | | |
| Appearance | -0.187 | | | | | | | | |
| Clothes | -0.365 | **0.102** | | | | | | | |
| Packaging | -0.139 | -0.098 | -0.143 | | | | | | |
| Menu | 0.058 | -0.153 | -0.139 | -0.136 | | | | | |
| UnfamEnv | -0.083 | -0.232 | -0.016 | -0.225 | 0.08 | | | | |
| FamEnv | -0.178 | -0.231 | -0.168 | -0.02 | -0.261 | -0.069 | | | |
| Street | -0.361 | 0.003 | -0.095 | -0.053 | -0.162 | -0.179 | -0.006 | | |
| Shopping | -0.181 | -0.085 | -0.191 | -0.223 | -0.053 | 0.064 | -0.005 | 0.046 | |

Residual correlations were assessed using Yen's Q3 statistic. Potential local dependency was identified where residual correlations exceeded the mean residual correlation by more than 0.20. The mean residual correlation was -0.113, giving a criterion of 0.087. The Appearance-Clothes pair exceeded this criterion (Q3 = 0.102) and was retained following review.

**Supplementary Table S6. Differential item functioning (DIF) analyses across country of recruitment, sex, age group, diagnosis, and disease duration in the Visual Functioning scale.**

| **DIF by country of recruitment (UK vs non-UK)** | | | | |
|---|---|---|---|---|
| **Item** | **Uniform DIF F (df)** | **P** | **Non-uniform DIF F (df)** | **P** |
| Technology | 0.029 (1) | 0.866 | 1.053 (2) | 0.352 |
| Appearance | 2.304 (1) | 0.131 | 1.972 (2) | 0.143 |
| Clothes | 3.212 (1) | 0.075 | 1.670 (2) | 0.192 |
| Packaging | 3.847 (1) | 0.052 | 1.395 (2) | 0.251 |
| Menu | 1.274 (1) | 0.261 | 0.667 (2) | 0.515 |
| UnfamEnv | 2.822 (1) | 0.095 | 0.524 (2) | 0.593 |
| FamEnv | 0.194 (1) | 0.661 | 0.145 (2) | 0.865 |
| Street | 0.483 (1) | 0.488 | 0.065 (2) | 0.937 |

| | | | | | | |
|---|---|---|---|---|---|---|
| Shopping | 0.004 | (1) | 0.951 | 2.852 | (2) | 0.061 |
| **DIF by sex (male vs female)** | | | | | | |
| **Item** | **Uniform DIF F** | **(df)** | **P** | **Non-uniform DIF F** | **(df)** | **P** |
| Technology | 2.007 | (1) | 0.159 | 2.827 | (2) | 0.062 |
| Appearance | 1.302 | (1) | 0.256 | 4.583 | (2) | 0.012 |
| Clothes | 0.141 | (1) | 0.708 | 3.350 | (2) | 0.038 |
| Packaging | 0.075 | (1) | 0.785 | 0.193 | (2) | 0.824 |
| Menu | 1.056 | (1) | 0.306 | 0.764 | (2) | 0.468 |
| UnfamEnv | 2.157 | (1) | 0.144 | 2.300 | (2) | 0.104 |
| FamEnv | 0.159 | (1) | 0.690 | 1.213 | (2) | 0.300 |
| Street | 0.330 | (1) | 0.567 | 2.008 | (2) | 0.138 |
| Shopping | 0.298 | (1) | 0.586 | 1.548 | (2) | 0.216 |
| **DIF by age group (<25, 25 to 50, and >50 years)** | | | | | | |
| **Item** | **Uniform DIF F** | **(df)** | **P** | **Non-uniform DIF F** | **(df)** | **P** |
| Technology | 2.948 | (2) | 0.056 | 0.899 | (4) | 0.466 |
| Appearance | 2.687 | (2) | 0.071 | 0.779 | (4) | 0.541 |
| Clothes | 0.785 | (2) | 0.458 | 0.939 | (4) | 0.443 |
| Packaging | 0.013 | (2) | 0.987 | 1.366 | (4) | 0.248 |
| Menu | 0.498 | (2) | 0.609 | 1.331 | (4) | 0.261 |
| UnfamEnv | 0.343 | (2) | 0.710 | 0.649 | (4) | 0.628 |
| FamEnv | 1.174 | (2) | 0.312 | 1.650 | (4) | 0.165 |
| Street | 1.121 | (2) | 0.329 | 0.519 | (4) | 0.722 |
| Shopping | 5.756 | (2) | 0.004 | 1.273 | (4) | 0.283 |
| **DIF by diagnosis (DOA vs LHON)** | | | | | | |
| **Item** | **Uniform DIF F** | **(df)** | **P** | **Non-uniform DIF F** | **(df)** | **P** |
| Technology | 2.617 | (1) | 0.108 | 2.885 | (2) | 0.059 |
| Appearance | 0.110 | (1) | 0.741 | 0.287 | (2) | 0.751 |

| | | | | | | |
|---|---|---|---|---|---|---|
| Clothes | 4.349 | (1) | 0.039 | -0.337 | (2) | 1.000 |
| Packaging | 3.373 | (1) | 0.068 | 4.017 | (2) | 0.020 |
| Menu | 0.127 | (1) | 0.722 | 1.252 | (2) | 0.289 |
| UnfamEnv | 0.002 | (1) | 0.961 | 0.076 | (2) | 0.927 |
| FamEnv | 0.322 | (1) | 0.571 | 0.344 | (2) | 0.709 |
| Street | 4.784 | (1) | 0.030 | 1.278 | (2) | 0.282 |
| Shopping | 2.395 | (1) | 0.124 | -0.119 | (2) | 1.000 |
| **DIF by duration since onset of vision loss (<1, 1 to 5, >5 years)** | | | | | | |
| **Item** | **Uniform DIF F** | **(df)** | **P** | **Non-uniform DIF F** | **(df)** | **P** |
| Technology | 1.468 | (2) | 0.234 | 0.501 | (3) | 0.682 |
| Appearance | 0.857 | (2) | 0.427 | -0.301 | (3) | 1.000 |
| Clothes | 0.411 | (2) | 0.664 | 0.410 | (3) | 0.746 |
| Packaging | 1.149 | (2) | 0.320 | 0.755 | (3) | 0.521 |
| Menu | 0.306 | (2) | 0.737 | 0.633 | (3) | 0.595 |
| UnfamEnv | 1.070 | (2) | 0.346 | 1.718 | (3) | 0.166 |
| FamEnv | 3.687 | (2) | 0.027 | 0.448 | (3) | 0.719 |
| Street | 1.139 | (2) | 0.323 | 2.061 | (3) | 0.108 |
| Shopping | 0.102 | (2) | 0.903 | 0.850 | (3) | 0.469 |

P values are unadjusted. Statistical significance was assessed using the Bonferroni-adjusted significance threshold of $P < 0.001852$, as determined by RUMM2030.

### SOCIAL FUNCTIONING SCALE

**Supplementary Table S7. Item locations and threshold estimates for the Social Functioning scale.**

| Item | Code | Location (logits) | Threshold locations (logits) | Threshold Ordering |
| --- | --- | --- | --- | --- |
| 1. Your ability to educate yourself, study, or take part in training | StudyTrain | -0.393 | -1.416, -0.689, 0.927 | Ordered |
| 2. Fulfilling your roles and duties at work or at home | Roles | -0.317 | -2.070, -0.576, 1.695 | Ordered |
| 3. Taking part in social activities | SocAct | -0.279 | -1.960, -0.056, 1.180 | Ordered |
| 4. Interacting with strangers | Strangers | -0.181 | -1.161, -0.077, 0.696 | Ordered |
| 5. Felt like you were missing out | MissingOut | -0.154 | -0.932, -0.167, 0.637 | Ordered |
| 6. Needed help from others | NeedHelp | 0.269 | -1.579, 0.180, 2.204 | Ordered |
| 7. Recognising faces or facial expressions | Faces | 1.055 | 0.256, 0.845, 2.063 | Ordered |

**Supplementary Figure S2. Threshold map for the Social Functioning scale.**

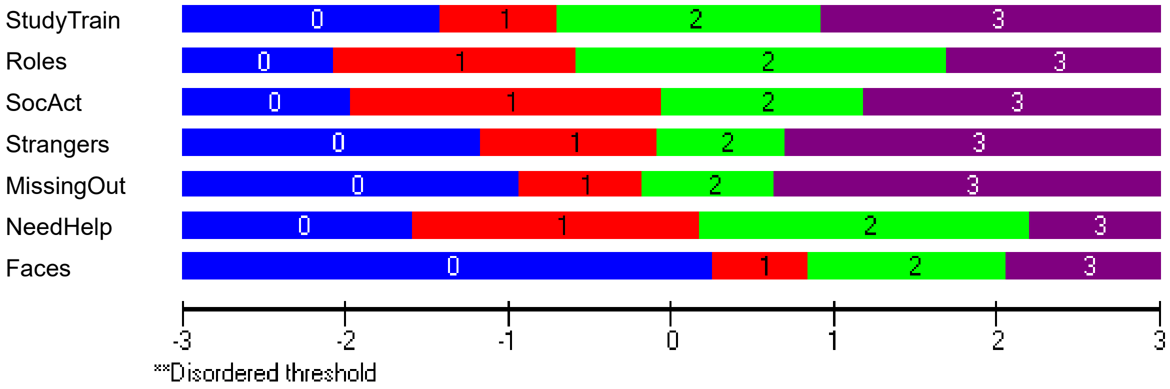

**Supplementary Table S8. Residual correlation matrix for assessing local dependency in the Social Functioning scale.**

| **Item** | SocAct | Faces | Strangers | Roles | StudyTrain | MissingOut | NeedHelp |
|---|---|---|---|---|---|---|---|
| SocAct | | | | | | | |
| Faces | -0.158 | | | | | | |
| Strangers | -0.101 | **0.131** | | | | | |
| Roles | -0.152 | -0.165 | -0.237 | | | | |
| StudyTrain | -0.292 | -0.178 | -0.206 | **0.129** | | | |
| MissingOut | -0.063 | -0.228 | -0.371 | -0.305 | -0.226 | | |
| NeedHelp | -0.229 | -0.216 | -0.225 | -0.181 | -0.256 | **0.090** | |

Residual correlations were assessed using Yen's Q3 statistic. Potential local dependency was identified where residual correlations exceeded the mean residual correlation by more than 0.20. The mean residual correlation was -0.164, giving a criterion of 0.036. Three item pairs (Faces–Strangers, Roles–StudyTrain, and MissingOut–NeedHelp) exceeded this criterion and were retained following review.

**Supplementary Table S9. Differential item functioning (DIF) analyses across country of recruitment, sex, age group, diagnosis, and disease duration in the Social Functioning scale.**

| **DIF by country of recruitment (UK vs non-UK)** | | | | | | |
|---|---|---|---|---|---|---|
| **Item** | **Uniform DIF F** | **(df)** | **P** | **Non-uniform DIF F** | **(df)** | **P** |
| SocAct | 0.996 | (1) | 0.320 | 0.712 | (2) | 0.492 |
| Faces | 3.261 | (1) | 0.073 | 1.125 | (2) | 0.327 |
| Strangers | 0.318 | (1) | 0.573 | 3.155 | (2) | 0.046 |
| Roles | 0.770 | (1) | 0.382 | 0.412 | (2) | 0.663 |
| StudyTrain | 0.008 | (1) | 0.929 | 2.805 | (2) | 0.064 |
| MissingOut | 0.005 | (1) | 0.945 | 0.789 | (2) | 0.456 |
| NeedHelp | 2.306 | (1) | 0.131 | 0.837 | (2) | 0.435 |
| **DIF by sex (male vs female)** | | | | | | |
| **Item** | **Uniform DIF F** | **(df)** | **P** | **Non-uniform DIF F** | **(df)** | **P** |

| | | | | | | |
|---|---|---|---|---|---|---|
| SocAct | 0.678 | (1) | 0.412 | 1.416 | (2) | 0.246 |
| Faces | 1.238 | (1) | 0.268 | 2.188 | (2) | 0.116 |
| Strangers | 0.634 | (1) | 0.427 | 1.056 | (2) | 0.350 |
| Roles | 0.364 | (1) | 0.547 | 2.564 | (2) | 0.081 |
| StudyTrain | 0.667 | (1) | 0.415 | 1.212 | (2) | 0.301 |
| MissingOut | 0.645 | (1) | 0.423 | 0.015 | (2) | 0.985 |
| NeedHelp | 0.320 | (1) | 0.573 | 0.118 | (2) | 0.889 |
| **DIF by age group (<25, 25 to 50, and >50 years)** | | | | | | |
| **Item** | **Uniform DIF F** | **(df)** | **P** | **Non-uniform DIF F** | **(df)** | **P** |
| SocAct | 0.629 | (2) | 0.534 | 0.718 | (4) | 0.581 |
| Faces | 0.527 | (2) | 0.592 | 0.223 | (4) | 0.925 |
| Strangers | 0.707 | (2) | 0.495 | 0.748 | (4) | 0.561 |
| Roles | 4.469 | (2) | 0.013 | 2.089 | (4) | 0.086 |
| StudyTrain | 0.127 | (2) | 0.881 | 0.822 | (4) | 0.513 |
| MissingOut | 0.003 | (2) | 0.997 | 0.101 | (4) | 0.982 |
| NeedHelp | 1.256 | (2) | 0.288 | 2.680 | (4) | 0.034 |
| **DIF by diagnosis (DOA vs LHON)** | | | | | | |
| **Item** | **Uniform DIF F** | **(df)** | **P** | **Non-uniform DIF F** | **(df)** | **P** |
| SocAct | 0.046 | (1) | 0.831 | 0.030 | (2) | 0.971 |
| Faces | 1.236 | (1) | 0.268 | 0.309 | (2) | 0.735 |
| Strangers | 1.418 | (1) | 0.236 | 0.413 | (2) | 0.663 |
| Roles | 0.430 | (1) | 0.513 | 0.625 | (2) | 0.537 |
| StudyTrain | 0.479 | (1) | 0.490 | 4.589 | (2) | 0.012 |
| MissingOut | 0.175 | (1) | 0.677 | 0.985 | (2) | 0.376 |
| NeedHelp | 0.016 | (1) | 0.899 | 0.184 | (2) | 0.832 |
| **DIF by duration since onset of vision loss (<1, 1 to 5, >5 years)** | | | | | | |
| **Item** | **Uniform DIF F** | **(df)** | **P** | **Non-uniform DIF F** | **(df)** | **P** |

| | | | | |
|---|---|---|---|---|
| SocAct | 2.021 (2) | 0.136 | 1.912 (2) | 0.151 |
| Faces | 0.669 (2) | 0.514 | -0.026 (2) | 1.000 |
| Strangers | 0.148 (2) | 0.862 | 1.062 (2) | 0.348 |
| Roles | 1.653 (2) | 0.195 | 1.985 (2) | 0.141 |
| StudyTrain | 0.651 (2) | 0.523 | 0.461 (2) | 0.631 |
| MissingOut | 0.173 (2) | 0.842 | 2.148 (2) | 0.120 |
| NeedHelp | 1.130 (2) | 0.326 | 2.632 (2) | 0.075 |

P values are unadjusted. Statistical significance was assessed using the Bonferroni-adjusted significance threshold of $P < 0.002381$, as determined by RUMM2030.

### MENTAL WELLBEING SCALE

**Supplementary Table S10. Item locations and threshold estimates for the Mental Wellbeing scale.**

| Item | Code | Location (logits) | Threshold locations (logits) | Threshold Ordering |
| --- | --- | --- | --- | --- |
| 1. Felt guilty | Guilty | −0.881 | −2.109, −0.004, −0.529 | **Disordered** |
| 2. Felt embarrassed asking for help | AskHelp | 0.114 | −0.907, 0.377, 0.872 | Ordered |
| 3. Felt like you were a burden | Burden | 0.177 | −1.188, 0.049, 1.671 | Ordered |
| 4. Felt worried about coping with everyday life | WorryCope | 0.259 | −1.041, 0.200, 1.617 | Ordered |
| ‘Withdrawn’ super-item:<br>5. Felt sad or low<br>6. Felt lonely or isolated | Withdrawn | 0.33 | −1.070, −0.521, −0.115, 0.350, 1.076, 2.263 | Ordered |

**Supplementary Figure S3. Threshold map for the Mental Wellbeing scale.**

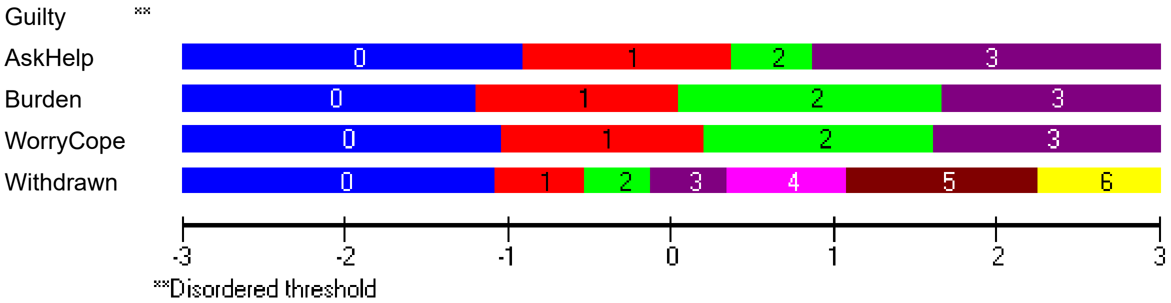

**Supplementary Table S11. Residual correlation matrix for assessing local dependency in the Mental Wellbeing scale.**

| **Item** | Withdrawn | AskHelp | Guilty | Burden | WorryCope |
| --- | --- | --- | --- | --- | --- |
| Withdrawn | | | | | |
| AskHelp | -0.445 | | | | |
| Guilty | -0.241 | -0.074 | | | |
| Burden | -0.462 | -0.136 | -0.079 | | |
| WorryCope | -0.157 | -0.272 | -0.38 | -0.089 | |

Residual correlations were assessed using Yen's Q3 statistic. Potential local dependency was identified where residual correlations exceeded the mean residual correlation by more than 0.20. The mean residual correlation was -0.234, giving a criterion of -0.034. No item pairs were identified.

**Supplementary Table S12. Differential item functioning (DIF) analyses across country of recruitment, sex, age group, diagnosis, and disease duration in the Mental Wellbeing scale.**

| **DIF by country of recruitment (UK vs non-UK)** | | | | |
| --- | --- | --- | --- | --- |
| **Item** | **Uniform DIF F (df)** | **P** | **Non-uniform DIF F (df)** | **P** |
| Withdrawn | 0.566 (1) | 0.453 | 0.218 (2) | 0.805 |
| AskHelp | 1.360 (1) | 0.246 | 1.085 (2) | 0.341 |
| Guilty | 2.432 (1) | 0.121 | 0.718 (2) | 0.489 |
| Burden | 6.556 (1) | 0.012 | 1.109 (2) | 0.333 |
| WorryCope | 5.164 (1) | 0.025 | 0.084 (2) | 0.920 |
| **DIF by sex (male vs female)** | | | | |
| **Item** | **Uniform DIF F (df)** | **P** | **Non-uniform DIF F (df)** | **P** |
| Withdrawn | 0.213 (1) | 0.645 | 0.883 (2) | 0.416 |
| AskHelp | 1.249 (1) | 0.266 | 0.118 (2) | 0.889 |
| Guilty | 0.308 (1) | 0.580 | 0.978 (2) | 0.379 |
| Burden | 0.379 (1) | 0.539 | 2.491 (2) | 0.087 |
| WorryCope | 0.261 (1) | 0.610 | 2.820 (2) | 0.063 |

| | | | | | | |
|---|---|---|---|---|---|---|
| **DIF by age group (<25, 25 to 50, and >50 years)** | | | | | | |
| **Item** | **Uniform DIF F** | **(df)** | **P** | **Non-uniform DIF F** | **(df)** | **P** |
| Withdrawn | 0.090 | (2) | 0.914 | 3.681 | (4) | 0.007 |
| AskHelp | 3.486 | (2) | 0.033 | 1.132 | (4) | 0.344 |
| Guilty | 2.863 | (2) | 0.061 | 0.997 | (4) | 0.412 |
| Burden | 2.386 | (2) | 0.096 | 2.539 | (4) | 0.043 |
| WorryCope | 3.322 | (2) | 0.039 | 0.576 | (4) | 0.680 |
| **DIF by diagnosis (DOA vs LHON)** | | | | | | |
| **Item** | **Uniform DIF F** | **(df)** | **P** | **Non-uniform DIF F** | **(df)** | **P** |
| Withdrawn | 3.295 | (1) | 0.072 | -0.082 | (2) | 1.000 |
| AskHelp | 2.189 | (1) | 0.141 | -0.020 | (2) | 1.000 |
| Guilty | 0.002 | (1) | 0.961 | 0.045 | (2) | 0.956 |
| Burden | 1.656 | (1) | 0.200 | 0.100 | (2) | 0.904 |
| WorryCope | 1.618 | (1) | 0.206 | 0.419 | (2) | 0.658 |
| **DIF by duration since onset of vision loss (<1, 1 to 5, >5 years)** | | | | | | |
| **Item** | **Uniform DIF F** | **(df)** | **P** | **Non-uniform DIF F** | **(df)** | **P** |
| Withdrawn | 1.322 | (2) | 0.270 | 1.437 | (2) | 0.241 |
| AskHelp | 0.842 | (2) | 0.433 | 0.049 | (2) | 0.953 |
| Guilty | 0.443 | (2) | 0.643 | 1.644 | (2) | 0.197 |
| Burden | 0.778 | (2) | 0.461 | 3.481 | (2) | 0.034 |
| WorryCope | 0.497 | (2) | 0.609 | 0.385 | (2) | 0.681 |

P values are unadjusted. Statistical significance was assessed using the Bonferroni-adjusted significance threshold of $P < 0.003333$, as determined by RUMM2030.
