## Supplementary Table S1 for "Development of the Cambridge Mitochondrial Visual Impairment - Inherited Optic Neuropathy Impact Questionnaire (mitoVISION-IQ)"

### Supplementary Table S1. Rate of incomplete responses, comprising missing responses and not applicable responses across all items of the draft mitoVISION-IQ

| Item | Missing responses | Not applicable responses | Total incomplete responses |
| --- | --- | --- | --- |
| 1. Looking after your appearance, e.g. grooming, shaving, or makeup | 1 (0.6%) | 3 (1.8%) | 4 (2.4%) |
| 2. Picking and matching clothes of different colours | 1 (0.6%) | 1 (0.6%) | 2 (1.2%) |
| 3. Opening packaging, e.g. food | 1 (0.6%) | 0 (0%) | 1 (0.6%) |
| 4. Preparing yourself a meal from scratch | 2 (1.2%) | 9 (5.3%) | 11 (6.5%) |
| 5. Watching and enjoying programmes on TV | 1 (0.6%) | 4 (2.4%) | 5 (3.0%) |
| 6. Getting about outdoors in familiar environments | 3 (1.8%) | 0 (0%) | 3 (1.8%) |
| 7. Getting about in unfamiliar environments | 1 (0.6%) | 2 (1.2%) | 3 (1.8%) |
| 8. Travelling or using public transport | 0 (0%) | 18 (10.7%) | 18 (10.7%) |
| 9. Taking extra care when crossing the street | 1 (0.6%) | 4 (2.4%) | 5 (3.0%) |
| 10. Taking extra care when going down steps or stairs | 0 (0%) | 3 (1.8%) | 3 (1.8%) |
| 11. Reading a menu | 1 (0.6%) | 4 (2.4%) | 5 (3.0%) |
| 12. Using a computer | 0 (0%) | 3 (1.8%) | 3 (1.8%) |
| 13. Shopping in a store | 0 (0%) | 6 (3.6%) | 6 (3.6%) |
| 14. Bothered by glare or light sensitivity | 3 (1.8%) | 1 (0.6%) | 4 (2.4%) |
| 15. Felt like you were missing out | 1 (0.6%) | 0 (0%) | 1 (0.6%) |
| 16. Felt worried about coping with everyday life | 1 (0.6%) | 2 (1.2%) | 3 (1.8%) |
| 17. Felt like you were a burden | 0 (0%) | 3 (1.8%) | 3 (1.8%) |
| 18. Felt guilty | 2 (1.2%) | 4 (2.4%) | 6 (3.6%) |
| 19. Felt embarrassed | 1 (0.6%) | 1 (0.6%) | 2 (1.2%) |
| 20. Felt lonely or isolated | 0 (0%) | 2 (1.2%) | 2 (1.2%) |
| 21. Felt sad or low | 1 (0.6%) | 1 (0.6%) | 2 (1.2%) |
| 22. Felt embarrassed asking for help | 1 (0.6%) | 4 (2.4%) | 5 (3.0%) |
| 23. Taking part in social activities | 0 (0%) | 2 (1.2%) | 2 (1.2%) |
| 24. Fulfilling your roles and duties at work or at home | 1 (0.6%) | 13 (7.7%) | 14 (8.3%) |
| 25. Felt worried about your financial situation | 0 (0%) | 6 (3.6%) | 6 (3.6%) |
| 26. Your ability to educate yourself, study, or take part in training | 0 (0%) | 16 (9.5%) | 16 (9.5%) |
| 27. Needed help from others | 0 (0%) | 1 (0.6%) | 1 (0.6%) |
| 28. Recognising faces or facial expressions | 0 (0%) | 3 (1.8%) | 3 (1.8%) |
| 29. Interacting with strangers | 0 (0%) | 3 (1.8%) | 3 (1.8%) |
