## Supplementary Table S2 for "Development of the Cambridge Mitochondrial Visual Impairment - Inherited Optic Neuropathy Impact Questionnaire (mitoVISION-IQ)"

### Supplementary Table S2. Comparison of participants responding “not applicable” versus all other participants by age, in the items with the highest “not applicable” response rates

| Age groups | Not applicable | All other responses | *P*-value |
| --- | --- | --- | --- |
| *“Preparing yourself a meal from scratch”* | n=9 | n=156 | .010 |
| <25 years | 6 (66.7%) | 31 (19.9%) | |
| 25 – 50 years | 1 (11.1%) | 62 (39.7%) | |
| >50 years | 2 (22.2%) | 63 (40.4%) | |
| *“Travelling or using public transport”* | n=18 | n=149 | .060 |
| <25 years | 8 (44.4%) | 29 (19.5%) | |
| 25 – 50 years | 4 (22.2%) | 60 (40.3% | |
| >50 years | 6 (33.3%) | 60 (40.3%) | |
| *“Fulfilling your roles and duties at work or at home”* | n=13 | n=153 | .038 |
| <25 years | 5 (38.5%) | 32 (20.9%) | |
| 25 – 50 years | 1 (7.7%) | 63 (41.2%) | |
| >50 years | 7 (53.8%) | 58 (37.9%) | |
| *“Your ability to educate yourself, study, or take part in training”* | n=16 | n=151 | .066 |
| <25 years | 2 (12.5%) | 35 (23.2%) | |
| 25 – 50 years | 3 (18.8%) | 61 (40.4%) | |
| >50 years | 11 (68.8%) | 55 (36.4%) | |

Difference in proportion of age groups between participants responding “not applicable” versus all other participants were compared using the Fisher exact test.
